# Fewer seizure generators, no clinical gain: a multicentre test of a two-speed Epileptor network

**DOI:** 10.64898/2026.12.18.26370878

**Authors:** Aftab Anwar, Navaid Zafar Rizvi

## Abstract

**Background:** Network models of seizure spread, the Virtual Epileptic Patient (VEP) among them, are proposed as aids to epilepsy surgery. They are usually judged against clinical labels. How they compare with simple rules applied to the same recording is rarely reported.

**Methods:** We added a fast, saturating coupling term to the Epileptor network used in the VEP, acting on the fast variable *x*_1_ alongside the original slow permittivity coupling. We call the result the two-speed model. Excitabilities were fitted to intracranial EEG recruitment times without access to clinical labels: in one patient and 30 patients at brain-region scale, and in 82 patients at contact scale (HUP, *n* = 52; ds003029, *n* = 30; five centres). At contact scale the network came from the patient’s own pre-ictal correlations. A minimal-generator-set search kept the fewest generators that still reproduced the recorded spread. Three clinical questions were tested against the slow coupling and against data-only rules: where the seizure-onset zone (SOZ) is, whether surgery will fail, and how the next seizure will spread. Analysis plans were time-stamped before each test. We repeated the fit under 22 changes to the pipeline (start map, removal order, six network measures including directed and distance-based ones, four detection settings, and a hierarchical fit across seizures), under nine changes to the coupling and activation functions, on networks with shuffled contact labels, and with an exhaustive search for the minimal set.

**Results:** The two-speed model needed far fewer generators (median 1 *vs* 27.5 contacts in HUP, 2 *vs* 25 in ds003029), kept excitabilities in clinical order, and placed more of its generators in the SOZ (0.66 *vs* 0.37; 0.62 *vs* 0.41). It did not beat the same number of earliest-onset channels (0.69; 0.72). The pre-specified outcome predictor failed (pooled AUC 0.57, *p* = 0.10; HUP 0.52). The best secondary readout reached AUC 0.68 (*p* = 0.008), close to a data rule (0.64). Copying a patient’s earlier seizures predicted the next one better than either model. Across the 22 pipeline variants, the number of generators stayed at a median of 1–2 (except 3–4 with directed or distance-based networks in HUP), and SOZ overlap stayed far above chance even with start maps that carried no onset information. The identity of the generators did not: equally good fits with largely different generator sets were found in 6–65% of HUP patients, and fitting seizures jointly did not make the sets more reproducible (*p* = 0.35). The outcome association weakened in most variants. The small number of generators followed from the chosen coupling rather than from the data: linear or less saturating fast coupling fitted the onsets as well or slightly better with a median of 3–15 generators. Shuffling the contact labels of the network worsened the fit in 78% of patients. An exhaustive search confirmed the greedy minimal set as the smallest in 62 of 82 patients, but in 38 of 80 several sets of that size fitted equally well, usually with no contact in common. No outcome readout survived Holm correction (best, adjusted one-sided *p* = 0.06).

**Conclusions:** Fast, saturating coupling lets the Epileptor network account for recorded seizures with few generators and with excitabilities in clinical order, and the generators lie roughly where seizures start. How few is set by the form of the coupling, not by the data, and which contacts are generators is not identifiable. On 82 patients the model did not outperform rules read off the recording. We suggest that data-only baselines, robustness checks and identifiability analyses be reported whenever clinical value is claimed for a virtual-patient model.

## 1 Introduction

About one person in three with epilepsy keeps having seizures on medication. For focal epilepsy, surgery can stop them, but only if the tissue that generates the seizures, the epileptogenic zone (EZ), is removed or disconnected. The EZ cannot be observed directly. Surgical teams work instead from the seizure-onset zone (SOZ), the contacts on intracranial EEG (iEEG) where seizures are seen to start, and plan the resection or ablation around it [15, 16]. In the two cohorts studied here, about a third of operated patients were not seizure-free.

Personalised network models try to add mechanism to this decision. The Epileptor [12] describes the onset, evolution and offset of a focal seizure with a fast subsystem, a slower spike-wave subsystem and a slow permittivity variable *z*. The Virtual Epileptic Patient [VEP; 13] places one Epileptor in each brain region and couples the regions through the patient’s structural connectome. Each region gets an excitability *x*_0_, fitted so that the network reproduces the patient’s seizures, and the fitted network can then be used to try resections in silico. In this framework regions influence each other only through *z* [22], so recruitment is paced by the slow time constant *τ*_0_. Later work added patient-specific propagation [23, 24], Bayesian inference [6], neural-field versions at higher resolution [30] and a retrospective clinical evaluation [31]. Others have built models on functional rather than structural connectivity [19] and studied how the dynamical type of a seizure affects the way it recruits neighbouring tissue [14, 25].

We came to this study from two practical problems. The first appeared when we fitted the VEP network to recorded seizures. To make the seizure spread, the fit made the propagation regions more excitable than the EZ, often far beyond the value at which an isolated region seizes by itself. If we instead held the excitabilities in the order clinicians would expect, with the EZ above threshold and the propagation zone below, slow coupling did not spread the seizure at all. Experimental work points to a different mechanism for local spread: seizing tissue bombards its neighbours with excitatory synaptic input, and the neighbours are recruited once this input overcomes their feedforward inhibition [18, 27, 29]. That process acts within seconds, on the fast variables, not only through slow changes in permittivity.

The second problem is how such models are evaluated. They are compared with clinical labels and sometimes with other biomarkers [1, 15, 16]. Two rules that need no model at all are almost never shown alongside: call the earliest-onset channels the SOZ, and predict the next seizure by copying the last one. If a model cannot beat these on the same patients, its clinical value is hard to argue.

Here we add a fast, saturating coupling term to the Epileptor network and compare the resulting two-speed model with the original slow coupling. We look at fit quality and interpretability, and at three uses of a virtual patient: localising the SOZ, predicting surgical failure by virtual resection, and predicting the next seizure. Virtual patients were built at the scale of iEEG contacts, where surgery is planned, using only the recording. Both models were tested on two public multicentre datasets against each other and against data-only rules. We then tested how far these results depend on our own choices: initialisation, network measure, detection threshold and search order (Sections 2.9 and 3.6), the form of the fast coupling, the network topology and the greedy search (Sections 2.10 and 3.9), and we examined the stability of the inferred generators and the variation between seizures. All results are reported, including those that went against the model.

## 2 Methods

### 2.1 Data

Both datasets are public, de-identified iEEG releases under a CC0 licence (Table 1; Fig. 1).

**Figure 1.**
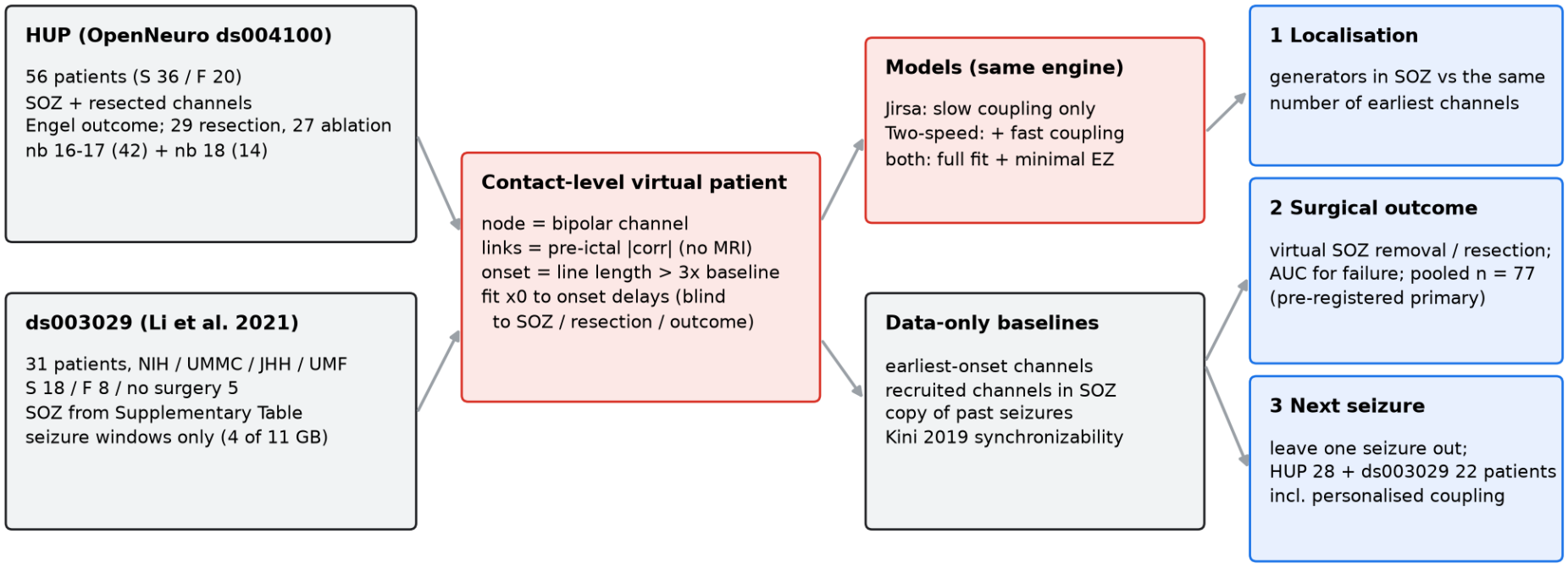
Study design. Recordings from two public cohorts were turned into contact-level virtual patients, fitted without clinical labels with the slow coupling and with the two-speed model, each with and without a minimal-set search, and scored on three clinical questions against data-only baselines.

**Table 1.** Cohorts.

|  | HUP (ds004100) | ds003029 |
|---|---|---|
| Patients with ictal data | 56 | 31 |
| Seizure-free / not seizure-free / not operated | 36 / 20 / 0 | 18 / 8 / 5 |
| Surgery | 29 resection, 27 laser ablation | resection |
| Centres | 1 | 4 (NIH 14, UMMC 9, JHH 7, UMF 1) |
| Bipolar channels per patient, median (IQR) | 90 (72–105) | 51 (41–76) |
| Seizures analysed per patient | 1–2 (46 with two) | 1–3 (22 with three) |
| SOZ channels per patient, median | 9 | 8 |
| Resected channels | available (median 9) | not available |
| Contact coordinates | available | not available |
| Scored at contact scale | 52 | 30 |
| Included in outcome test (failures) | 52 (18) | 25 (7) |

Seizure-free: Engel class I (HUP) or “S” in the table of Li et al. [16]; not seizure-free: Engel II–IV or “F”. Patients were not scored when no channel was recruited in the available recording (HUP 4, ds003029 1) or when no SOZ channel had been labelled (ds003029 1).

#### HUP

The Hospital of the University of Pennsylvania dataset [OpenNeuro ds004100; 1, 2, 15] has 58 patients with stereo-EEG or electrocorticography, Engel outcome, and channel-level annotations of the SOZ and of resected or ablated tissue, plus contact coordinates. We downloaded the one or two smallest ictal recordings per patient. Two patients were excluded: sub-HUP165 had no ictal recording, and sub-HUP132 had no SOZ or resection annotations. This left 56. The first 42 were analysed first, with ten held back until an interim analysis was finished; 14 more were added afterwards. The model settings (Table 2) and the pipeline were developed on the region-scale data and on the first HUP patients and were then kept fixed for the later HUP patients and for ds003029. Because development and test patients come from the same centre in HUP, HUP is not an independent validation cohort; ds003029 is the closest to one (Supplementary Fig. S1 gives the patient flow for every analysis).

**Table 2.** Model configurations.

| Model | *K* | *τ*<sub>0</sub> | *K*<sub>f</sub> | Description |
|---|---|---|---|---|
| Slow coupling, own settings | 6.65 | 7073 | 0 | working point tuned for slow coupling |
| Slow coupling | 0.77 | 2954 | 0 | same settings as two-speed, no fast term |
| Two-speed | 0.77 | 2954 | 11.8 | slow and fast coupling |

Each model was also evaluated after the minimal-set search (Section 2.6). In the next-seizure test on ds003029, *K* ∈ {0.5, 0.77, 1.2} and *K*<sub>f</sub> ∈ {2, 5, 11.8} were chosen per patient (Section 2.8); in HUP, *K*<sub>f</sub> ∈ {0, 2, 5, 11.8} was scanned.

#### ds003029

The Epilepsy-iEEG-Multicenter-Dataset [OpenNeuro ds003029, version 1.0.7; 16, 17] has 35 patients from the National Institutes of Health (NIH), the University of Maryland Medical Center (UMMC), Johns Hopkins Hospital (JHH) and the University of Miami (UMF). We downloaded only the segment from 60 s before to 70 s after each marked onset, for at most three seizures per patient. UMF patients 002–005 were left out because their files hold only a second or two around the onset mark, which left 31. The BIDS release has no SOZ or resection labels and no contact coordinates, so SOZ contacts, Engel and ILAE scores and outcome were taken from the supplementary table of Li et al. [16]. Of 359 labelled contacts, 340 (95%) were in the recordings; the others were presumably bad channels removed before release. Resected-contact lists are not available.

#### Region-scale development data

The single-patient comparison used sub-PID08 of the Penn 3T–7T dataset [NEMAR nm000454; 9, 20]: three seizures, 24 target regions in the Desikan–Killiany parcellation, and a normative connectome. The region-scale HUP analysis used the DK-84 and Destrieux-166 parcellations with a hybrid normative connectome (Section 2.5).

### 2.2 What is being localised

Four sets of contacts appear in this paper and they should not be confused. The EZ is the tissue whose removal stops the seizures; it is a theoretical construct and is never observed. The SOZ is the clinicians’ estimate of where seizures start, read from the iEEG. The resected set is what the surgeon removed or ablated, planned largely from the SOZ. The model’s generators are the contacts it places above the seizure threshold. The smallest set of generators that still reproduces the recorded spread, which we call the minimal generator set (“minimal EZ” in the code), is a parsimonious account of the recording, not an estimate of the EZ. Surgical outcome is the only one of these that bears on the EZ directly, and only in one direction: seizure freedom suggests that the EZ lay within the resection. Agreement with the SOZ therefore measures agreement with clinical judgement, not correctness.

### 2.3 Signal processing and recruitment times

Neighbouring contacts on the same shaft or grid row were re-referenced to bipolar pairs. A pair was kept only if both contacts were present and marked good in every seizure of that patient. Signals were band-pass filtered between 1 and 100 Hz (third-order Butterworth, zero phase) and notch filtered at 60 Hz.

Recruitment was detected from line length in 1 s windows moved in 0.5 s steps. A channel’s recruitment time was the first window, searched from 10 s before the clinical onset mark, where line length exceeded three times its pre-ictal median (*−*50 to *−*10 s) and stayed above it for at least 2.5 s. Where a ds003029 run had less than 60 s before the onset mark, the baseline was shortened to the data available. Times were taken relative to the earliest channel. With more than one seizure, a channel counted as recruited if it was recruited in at least half of them, with the median delay. Delays over 60 s counted as non-recruitment.

### 2.4 Network model

Each node is an EpileptorDP [12] as implemented in tvb-epilepsy:

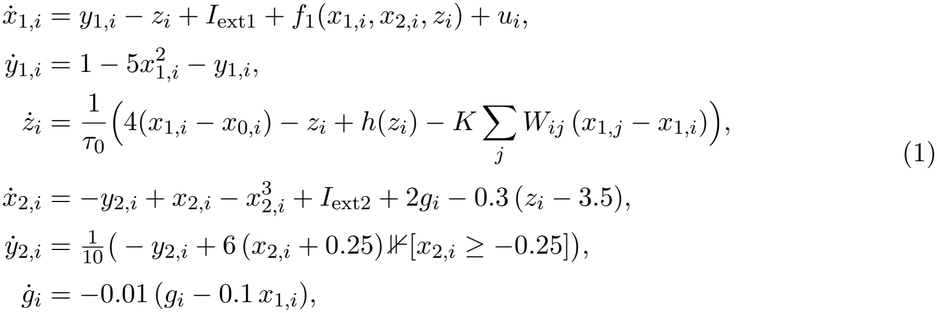

with 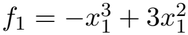 for *x*_1_ *<* 0 and *f*_1_ = (*− x*_2_ + 0.6(*z −* 4)^2^)*x*_1_ otherwise, *h*(*z*) = *−*0.1 *z*^7^ for *z <* 0 and zero otherwise, *I*_ext1_ = 3.1 and *I*_ext2_ = 0.45. Noise of variance 8.7 *×* 10^*−*4^ was added to *x*_2_ and *y*_2_. An isolated node seizes when *x*_0_ *> −*2.05; we call such nodes generators. A node is in seizure when *x*_1_ *> −*0.5. As in tvb-epilepsy, one second is 12.8 units of model time. Integration used Euler–Maruyama (step 0.05) in a compiled (numba) port of the tvb-epilepsy EpileptorDP, checked against The Virtual Brain [26].

The slow coupling of Proix et al. [22] and Jirsa et al. [13] is the *K* term in *ż*. The fast coupling enters 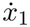:

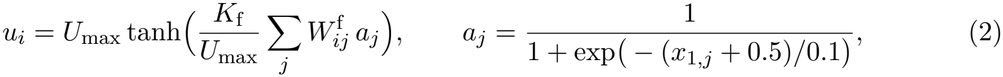

with *U*_max_ = 1 and *W* ^f^ = *W* . *W*_*ij*_ is the input that node *i* receives from node *j*, so an asymmetric (directed) matrix can be used without changing the equations. The term *a*_*j*_ is close to 0 between seizures and close to 1 during one, so a seizing neighbour pushes *x*_1,*i*_ within seconds, and the drive saturates.

#### How the fast term should be read

Equation (2) is phenomenological. It is not a model of synapses, and it has no separate excitatory and inhibitory populations. Our reading is as follows. The quantity *a*_*j*_ stands for the high firing of a seizing population and *u*_*i*_ for the net excitatory drive this produces in node *i*. The saturation reflects the fact that synaptic current is bounded. In tissue, the effect of that drive depends on the local balance between excitation and inhibition: feedforward inhibition at first vetoes the input and gives way only after sustained excitation [18, 27, 29]. In the model, this balance is not represented explicitly. It is absorbed into two quantities, the excitability *x*_0_, which sets how close a node is to seizing, and *K*_f_, which sets how strongly its neighbours can push it. Two consequences follow. A low fitted *x*_0_ can mean strong inhibition as well as low intrinsic excitability, and the model cannot tell them apart. And a single *K*_f_ for the whole network assumes the same balance everywhere. A variant in which the drive was additionally gated by a collapsible inhibitory restraint was tested in one patient (Section 3.1) and added nothing. The slow coupling keeps its usual interpretation as a slower process acting through *z* [22].

All models shared the integration engine, fitting procedure, noise seeds and search budget (Table 2). “Slow coupling” below means the model with the same *K* and *τ*_0_ as the two-speed model but *K*_f_ = 0, so the two differ only in the fast term. “Slow coupling, own settings” is the working point we had found best for slow coupling alone.

### 2.5 Virtual patients

At region scale each channel was assigned to a DK-84 (or Destrieux-166) region from its coordinates, and a region’s recruitment time was that of its earliest channel. The connectome was a normative hybrid: cortical links from the TVB default connectivity, and subcortical links from a template built from three subjects (sub-001, sub-005, sub-012) of the Virtual Epileptic Patient Cohort [3]. Regions without electrodes were set to *x*_0_ = *−*3.

At contact scale each bipolar channel was a node. *W* came from the patient’s own pre-ictal recording: absolute Pearson correlation in non-overlapping 1 s windows from *−*55 to *−*10 s, averaged; links below the patient’s median link set to zero; the rest squared; and *W* scaled so its mean node strength matched the DK-84 model. No imaging was used at this scale. Absolute values were used because the sign of a correlation between bipolar channels depends on the montage. The median threshold keeps the network sparse, and squaring increases the contrast between strong and weak links; both are conventional choices. Scaling to the DK-84 strength keeps *K* and *K*_f_ on the same scale at both resolutions. Section 2.9 replaces this measure with five others, and Section 2.10 keeps the weights but attaches them to the wrong contacts.

### 2.6 Fitting, minimal generator set and seizure margin

The excitabilities were fitted without SOZ labels, resection or outcome, by minimising the onset-delay loss

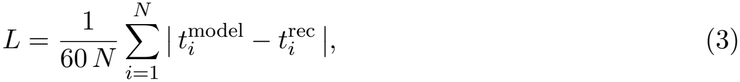

with *t* = 60 s for a channel that is not recruited. Model onsets were the median over two noise seeds of each node’s delay after the first simulated onset in a 200 s run. The fit was a fixed-point update: a channel that seized too late was made more excitable, one that seized too early less so (step 0.6, halved every five iterations, 14 iterations, *x*_0_ *∈* [*−*3.2, *−*1.2]), and the best map was kept. The start map put channels recruited within 2 s above threshold (*x*_0_ = *−*1.6), later ones below threshold in proportion to their delay, and unrecruited ones at *−*2.8. Because this start favours early channels as generators, we tested label-free starts as well (Section 2.9).

The minimal-set search then switched generators off one at a time, latest-recruited first, by setting *x*_0_ = *−*2.2, a value at which the channel can still be recruited by its neighbours. A switch-off was kept if the loss rose by at most 0.015 (about 1 s of mean delay error). What remains is the smallest set of generators the search could find that still accounts for the spread. Because the search is greedy, other orders can end at other sets; we tested this too, and compared the greedy set with an exhaustive search (Section 2.10).

After a virtual resection the removed channels were set to *x*_0_ = *−*5 and disconnected. The seizure margin was the smallest uniform rise *d* in the remaining excitabilities at which the network seized within 300 s in either of two seeds, found by bisection on [0, 1.2]. “Still seizes” was the fraction of three seeds in which any remaining node seized within 900 s. In HUP the removed set was the channels actually resected or ablated. In the pooled outcome test it was the SOZ in both datasets, because ds003029 has no resection lists.

### 2.7 Data-only baselines

For localisation the baseline was the *k* earliest-recruited channels, with *k* equal to the number of generators of the model being compared. For outcome we used the fraction of recruited channels inside the SOZ, the fraction of the three earliest channels inside the SOZ and, in HUP, the fraction of the SOZ or of recruited channels left in place after surgery; low values predicted failure. We also computed the change in synchronizability [*λ*_2_*/λ*_max_ of the correlation Laplacian; 15] from pre-ictal to early ictal in HUP. For the next seizure the baseline was to copy the recorded delays of the patient’s other seizure or seizures.

### 2.8 Clinical tests and statistics

#### Localisation

Per patient, the fraction of a model’s generators in the SOZ was compared with the fraction for the same number of earliest-onset channels (paired one-sided Wilcoxon signed-rank test). In seizure-free HUP patients we also computed a within-patient AUC for resected against non-resected channels, a target less tied to how the SOZ was drawn.

#### Surgical outcome

Each readout was scored by its AUC for failure, with 95% bootstrap intervals (2000 resamples) and one-sided Mann–Whitney tests. The pooled analysis used a one-sided permutation test with labels shuffled within each dataset (10 000 permutations). For every pooled readout we also report the two-sided *p*, Holm correction over the nine readouts, the precision–recall AUC, sensitivity, specificity and predictive values at a fixed threshold (the binary readout itself, a SOZ fraction below 0.5, or the median margin), the Brier score of a leave-one-out logistic model against that of the base rate, and the number of patients needed for 80% power at the observed AUC (Hanley–McNeil approximation, two-sided *α* = 0.05, same failure rate).

#### Next seizure

In HUP, 28 patients had two seizures; one was fitted and the other predicted, both ways round. In ds003029, 22 patients had three seizures and each was held out in turn. The coupling was chosen per patient by fitting each grid setting to one remaining seizure and scoring it on the other, then refitting the chosen setting to both and predicting the held-out seizure. The copy baseline was the mean of the two remaining seizures. Error was the mean absolute delay error on the unseen seizure; methods were compared with paired Wilcoxon tests. We also split the HUP prediction into three parts: which channels are recruited (F1 score), the order of recruitment (Spearman correlation over channels recruited in both seizures, at least four), and the timing error.

#### Analysis plans

Before each test we wrote down, with a time stamp, the primary measure, secondary measures and the result that would count as support (Supplementary Table S1). The plans were kept in the analysis notebooks and are released with the code; they were not deposited in a public registry before the tests. For the pooled outcome test the primary predictor (“two-speed model after the minimal-set search still seizes after SOZ removal”) was fixed after the ds003029 result was known, so HUP, where SOZ removal had not been scored, was named in advance as the replication. Support required pooled *p <* 0.05 and, in HUP alone, AUC above 0.5 with *p <* 0.10.

### 2.9 Robustness and identifiability analyses

The plan, the measures and how each measure would be read were time-stamped before any run, with two addenda, also written before their runs, covering per-seizure fits and the directed, structural and hierarchical variants. All variants used the two-speed model, the 82 scored patients, and the same engine, loss, fit and minimal-set rule. Each changed one element of the pipeline:

- *Start map*: uniform (*x*_0_ = *−*2.1 everywhere, no onset information), or *x*_0_ *∼ U* (*−*2.6, *−*1.6) drawn independently per channel (three seeds).
- *Removal order* of the minimal-set search: three random orders, and earliest-recruited first (the reverse of the main analysis), all starting from the main full fit.
- *Network*: phase-locking value and amplitude-envelope correlation (both 4–30 Hz), ridge-regularised partial correlation, conditional Granger causality, and two distance-based networks. Granger causality was estimated from a ridge multivariate autoregressive model (order 5, signals resampled to 128 Hz) of the same pre-ictal segment, as log(1+ΔRSS_*ij*_*/*RSS_*i*_) with ΔRSS_*ij*_ obtained from the full model’s coefficients; on synthetic signals with known one-way links it recovered the direction. No patient has diffusion MRI, so a patient-specific structural connectome was not possible. As a structural stand-in we used exp(*−d*_*ij*_*/λ*) with *d*_*ij*_ the distance between contact midpoints and *λ* = 10 or 20 mm (HUP only, since ds003029 has no coordinates). All networks went through the same thresholding and scaling as the main one.
- *Detection*: line-length ratio 2 or 4 (hold 2.5 s), or ratio 3 with a hold of 1.5 or 4 s. Recomputing the main setting from the raw data reproduced the stored recruitment times in all 87 patients.
- *Seizures*: each seizure fitted on its own (68 patients with at least two seizures), and a hierarchical fit. In the hierarchical fit each seizure has its own map, updated against that seizure’s recruitment times; after every iteration each map is pulled halfway to the patient mean (partial pooling). The patient-level map is the mean of the seizure maps at the best iteration, and the minimal-set search on it uses the mean per-seizure loss. It was started from the main start map and from the three random maps.

For each variant we report the median number of minimal-set generators, the fit error, the Jaccard similarity between the variant’s generator set and the main one (median *≥* 0.5 read as stable), the SOZ fraction against earliest-*k*, and the pooled outcome AUC of the best secondary readout. Identifiability was measured as the share of patients for whom a variant reached a fit error no more than 1 s worse than the main fit with a generator set of Jaccard *<* 0.5, that is, a different but equally good solution. The test of whether pooling seizures helps was stated in advance: Jaccard between the hierarchical fits from the main and random starts should exceed Jaccard between the single fits from the same starts (paired one-sided Wilcoxon, patients with at least two seizures). The plan also stated that if SOZ overlap under label-free starts fell to within 0.1 of chance, the localisation result would be attributed to the start map.

### 2.10 Model form, network and search checks

These checks were planned in writing before any run but without pre-stated pass criteria, so they are exploratory. All used the 82 scored patients and the same engine, start map, loss, fit and minimal-set rule as the main analysis, and each was refitted from scratch.

- *Coupling form*: linear fast coupling (*U*_max_ *→ ∞*, so 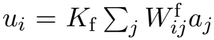) with *K*_f_ = 0.3, 1 and 3, and the saturating form with a ceiling *U*_max_ = 0.5 or 2. Linear coupling at *K*_f_ = 11.8 drove every node into seizure and was not usable; with node strengths of 2.5–4, a single seizing neighbour already saturates the main model’s drive, so the lower gains are the meaningful linear comparison.
- *Activation*: threshold of *a*_*j*_ at *x*_1_ = *−*1 or 0 instead of *−*0.5, and slope 0.02 (step-like) or 0.3 (soft) instead of 0.1.
- *Network topology*: the contact labels of *W* shuffled at random (three seeds). This keeps every weight and the distribution of node strengths but breaks which contacts are linked.
- *Exhaustive search*: every subset of the main full-fit generators, from one contact up to the size of the greedy minimal set, was kept as the generators with all others switched off, and accepted under the greedy rule’s own criterion (loss at most 0.015 above the full fit), up to 1000 subsets per patient.

For each variant we report the generators, the paired change in fit error against the main model, the Jaccard similarity with the main set, the SOZ fraction against earliest-*k*, and the pooled outcome AUC of the best secondary readout.

### 2.11 Software

Model configuration and equilibrium initial conditions used tvb-epilepsy, which is no longer maintained and runs only under Python 2.7; the network engine and fits therefore ran in a Python 2.7 environment and all analyses in Python 3, with both environments pinned in the code repository. The network engine was written with numba, EDF files were read with MNE-Python [5], and analyses used NumPy, SciPy and pandas. Every per-patient result is cached, so a full re-run reproduces each number in the paper.

## 3 Results

### 3.1 Fast coupling keeps excitabilities in clinical order

In Penn sub-PID08, four model variants were fitted to three seizures over 24 regions, each with 360 parameter sets (Fig. 3c). Slow coupling with the tvb-epilepsy excitability mapping scored 0.404 *±* 0.045 (mean *±* SD over seeds; Spearman *ρ* = 0.33 for recruitment order; 23 of 24 regions recruited). It got there by giving propagation regions excitabilities of up to +3, well above threshold and above the EZ. With the propagation zone held below threshold it did not spread at all (score 1.0). The two-speed model scored 0.263 *±* 0.004 (*ρ* = 0.67), recruited all 24 regions, and kept the excitabilities in clinical order: EZ above early-recruited regions, those above late-recruited regions, and those above healthy tissue. Adding a collapsible inhibitory restraint did not help (0.463). The gain had a price. Delay error in seconds was no lower (9.5 *vs* 9.3 s), and acceptable solutions were rarer in the search (14 *vs* 103).

### 3.2 One or two generators per seizure

Figure 2 shows sub-HUP094, seizure-free after surgery, with 67 channels all recruited within 22 s. Slow coupling matched the spread to within 1.2 s on average, but made 61 of the 67 channels generators (Fig. 2d): each channel seized on its own clock. The two-speed model matched the same spread from one generator (error 1.9 s; Fig. 2e), with every other channel pulled in through the network. With the SOZ removed, this model did not seize in 400 s (Fig. 2f).

**Figure 2.**
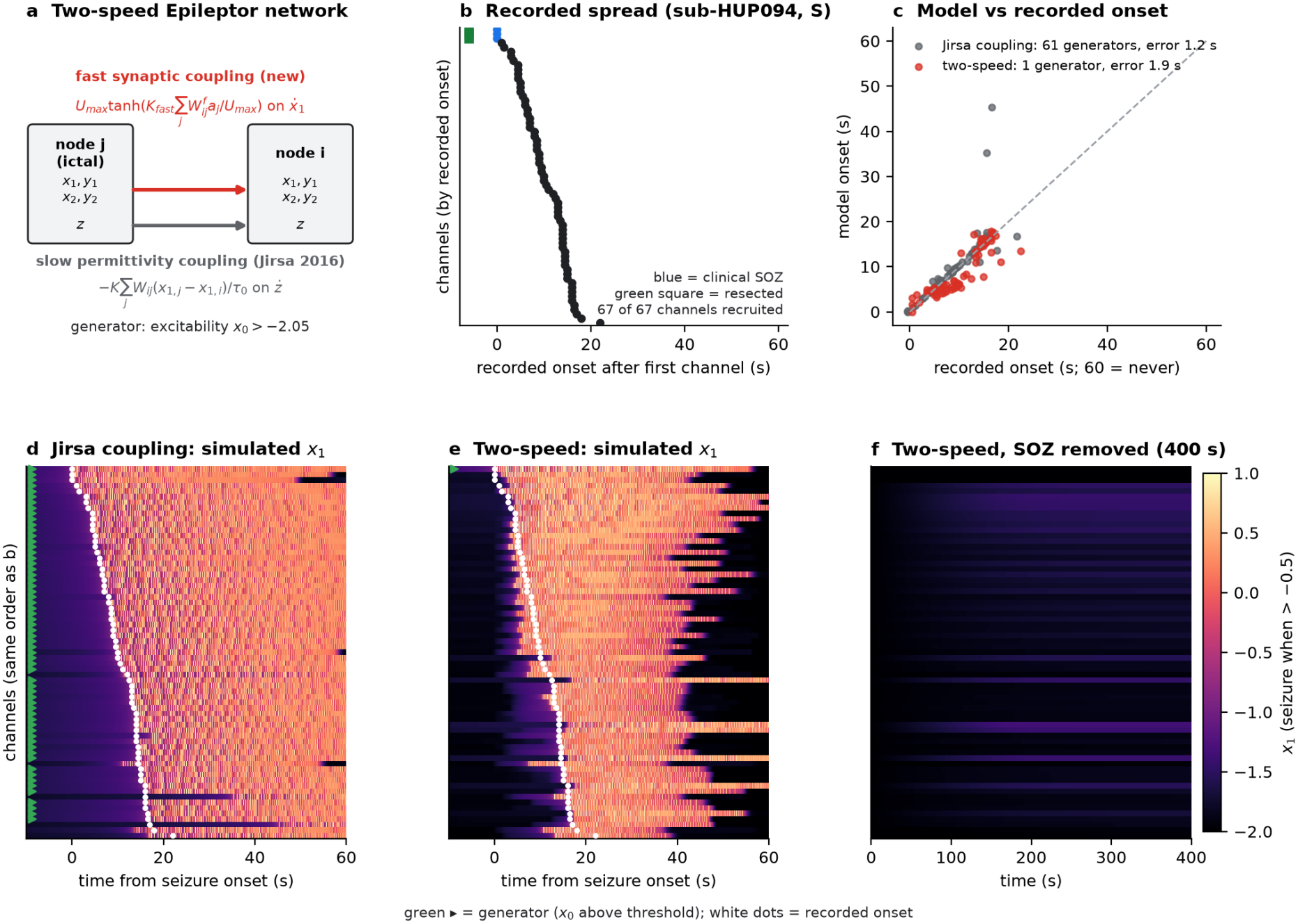
The two-speed Epileptor network and an example patient. (a) Coupling between two nodes: slow permittivity coupling on *z* (grey) and fast, saturating coupling on *x*_1_ driven by the ictal output *a*_*j*_ of neighbours (red). (b) Recorded recruitment in sub-HUP094 (seizure-free after resection; 67 bipolar channels), ordered by onset; blue, clinical SOZ; green squares, resected channels. (c) Model against recorded onset per channel. (d, e) Simulated *x*_1_ of every channel in the order of panel b, for slow coupling (61 generators, green triangles) and the two-speed model (one generator); white dots mark recorded onsets. (f) Two-speed model after removal of the clinical SOZ: no seizure in 400 s.

The pattern held across patients and scales (Fig. 3a; Table 3). At region scale (HUP, DK-84, 30 patients) the median number of generator regions was 3 with the two-speed model and 7.5 with slow coupling at the same settings. At contact scale, after the minimal-set search, it was 1 against 27.5 in HUP (52 patients) and 2 against 25 in ds003029 (30 patients). The two-speed model produced a seizure in every patient; slow coupling at its own settings did so in 44% of HUP and 33% of ds003029 patients.

**Table 3.** Fit and number of generators at contact scale (median per patient).

|  | HUP (*n* = 52) |  | ds003029 (*n* = 30) |  |
| Model | Generators | Fit error (s) | Generators | Fit error (s) |
|---|---|---|---|---|
| Slow coupling, own settings | 17.5 | 8.87 | 15 | 7.10 |
| Slow coupling | 32 | 0.17 | 27 | 0.15 |
| Slow coupling + minimal set | 27.5 | 1.00 | 25 | 0.94 |
| Two-speed | 6 | 1.94 | 3.5 | 2.97 |
| Two-speed + minimal set | **1** | 2.26 | **2** | 3.29 |

Fit error: mean absolute onset-delay error on the fitted seizure(s).

**Figure 3.**
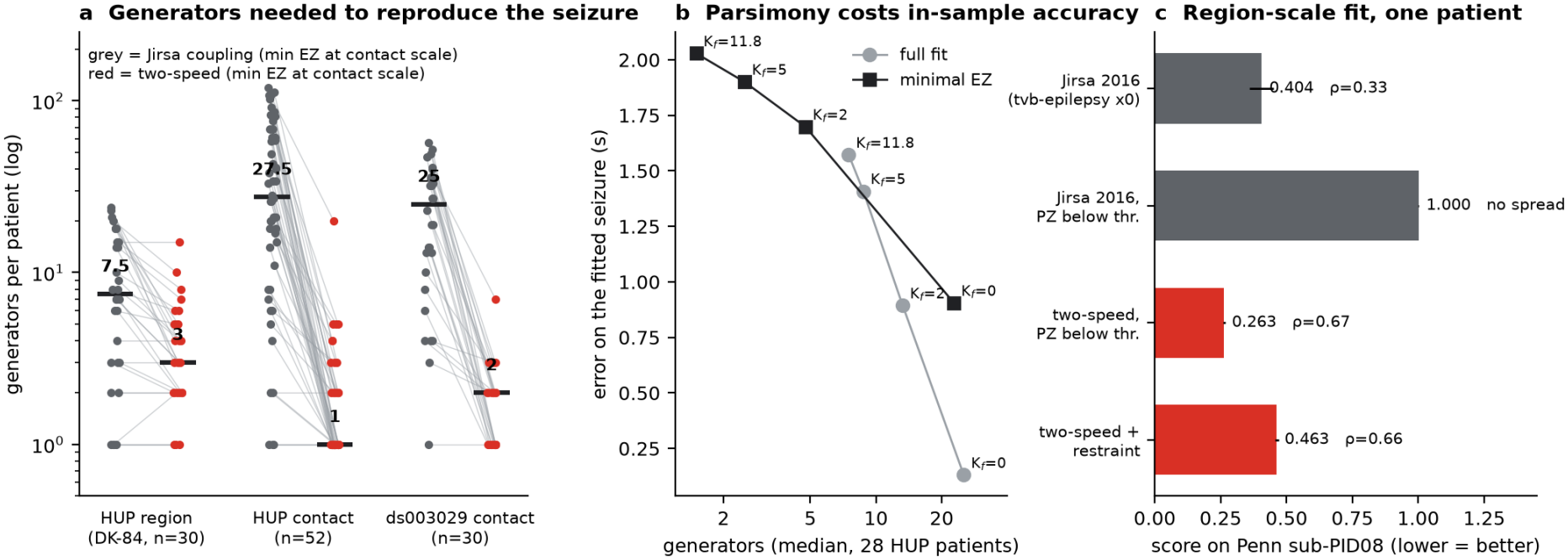
Number of generators and its cost. (a) Generators needed to reproduce each patient’s seizure; lines join the same patient. Region scale: HUP, DK-84, full fit. Contact scale: HUP and ds003029, after the minimal-set search. Bars and numbers are medians. (b) Median generators against median error on the fitted seizure as *K*_f_ increases (28 HUP patients), full fit (grey) and after the minimal-set search (black). (c) Region-scale fit in Penn sub-PID08 (lower is better; mean *±* SD over seeds); *ρ*, Spearman correlation of recruitment order.

Fewer generators meant a looser fit (Fig. 3b). In 28 HUP patients, raising *K*_f_ from 0 to 11.8 traded generators for timing error steadily. Without fast coupling the full fit used a median of 25 generators with 0.13 s error, and 22.75 generators with 0.91 s after the minimal-set search. With *K*_f_ = 2, 5 and 11.8 the minimal-set models used 4.75, 2.5 and 1.5 generators, at 1.70, 1.90 and 2.03 s. Slow coupling fits the timing closely because it can give nearly every recruited channel its own generator.

### 3.3 Localisation: closer to the SOZ than slow coupling, not closer than earliest onset

Two-speed generators were in the SOZ more often than slow-coupling generators (Table 4; Fig. 4): in HUP 0.66 after the minimal-set search and 0.55 for the full fit, against 0.37 and 0.34; in ds003029 0.62 and 0.61 against 0.41 and 0.40. Chance, the share of channels in the SOZ, was 0.13 and 0.21.

**Figure 4.**
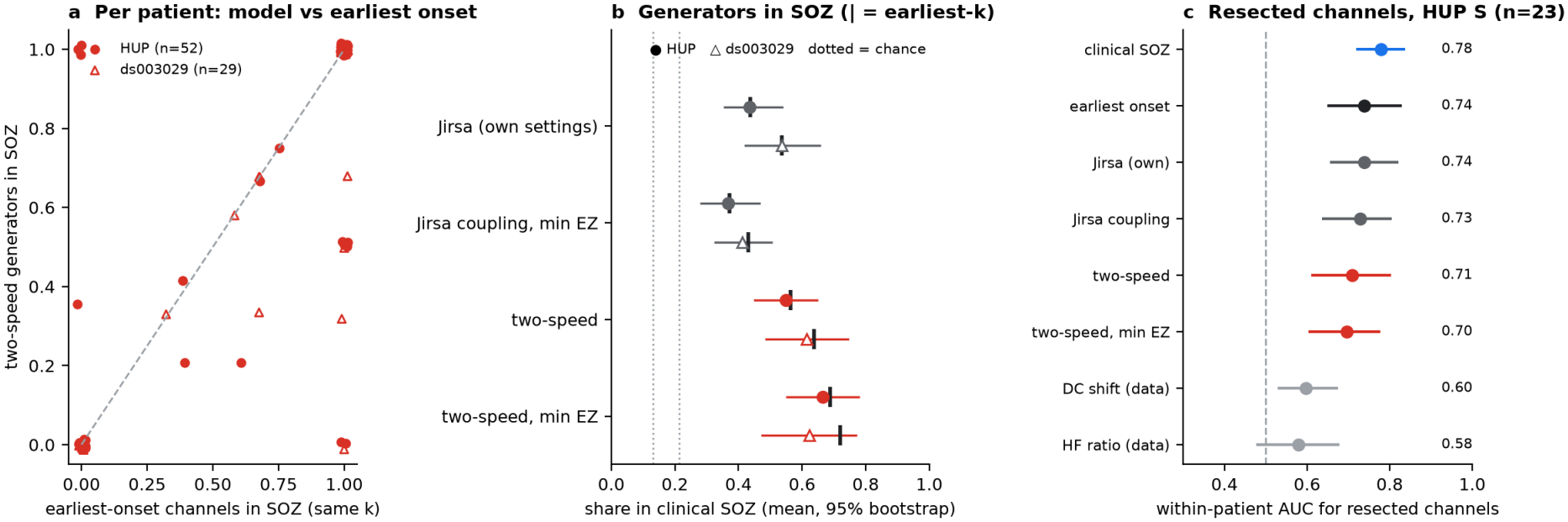
Localisation. (a) Per patient, fraction of two-speed generators (after minimal-set search) inside the SOZ against the fraction for the same number of earliest-onset channels; the diagonal marks ties. (b) Mean fraction inside the SOZ per model (circles, HUP; triangles, ds003029; 95% bootstrap CI); black tick, earliest-*k* baseline; dotted lines, chance. (c) Within-patient AUC for resected channels in seizure-free HUP patients.

**Table 4.** Fraction of generators inside the clinical SOZ.

|  | HUP (*n* = 52) |  | ds003029 (*n* = 29) |  |
| Model | Model | Earliest *k* | Model | Earliest *k* |
|---|---|---|---|---|
| Slow coupling, own settings | 0.44 | 0.44 | 0.54 | 0.54 |
| Slow coupling | 0.34 | 0.34 | 0.40 | 0.40 |
| Slow coupling + minimal set | 0.37 | 0.37 | 0.41 | 0.43 |
| Two-speed | 0.55 | 0.56 | 0.61 | 0.64 |
| Two-speed + minimal set | **0.66** | 0.69 | **0.62** | 0.72 |
| Chance | 0.13 |  | 0.21 |  |

Means over patients with at least one SOZ channel. “Earliest *k*”: the same number of earliest-onset channels as the model has generators.

Against the same number of earliest-onset channels the two-speed model did no better. In HUP the earliest-onset rule reached 0.69 (model better in 4 patients, worse in 8), and in ds003029 0.72 (better in none, worse in 5). No model was significantly better than its earliest-*k* baseline.

Against the resected channels of seizure-free HUP patients (*n* = 23; Fig. 4c), the clinical SOZ had the highest within-patient AUC (0.78), then earliest onset (0.74). The models followed: slow coupling at its own settings 0.74, slow coupling 0.73, two-speed 0.71, two-speed after the minimal-set search 0.70. A pre-ictal DC shift and a high-frequency power ratio did worst (0.60 and 0.58).

### 3.4 Surgical outcome

We started with readouts built on the channels actually resected in HUP (40 patients, 17 failures). None predicted failure convincingly once the number of tests is considered. For the two-speed model after the minimal-set search, AUC was 0.48 for “still seizes” and 0.51 for the seizure margin. Slow coupling after the minimal-set search reached 0.59 for “still seizes” (*p* = 0.04, uncorrected), and the share of its generators left unresected, a false-discovery score after Wang et al. [31], reached 0.645 (*p* = 0.06). The data rules gave 0.60 (SOZ left in place) and 0.61 (recruited channels left in place), and the synchronizability change of Kini et al. [15] gave 0.45. A separately planned test of a hidden, unsampled generator gave 0.60 (*p* = 0.15).

The pooled analysis with virtual SOZ removal covered 77 patients, 25 not seizure-free (Table 5; Fig. 5). The primary predictor reached a pooled AUC of 0.57 (95% CI 0.45–0.68; *p* = 0.10), and 0.52 (0.38–0.66) in HUP, the replication set, against 0.69 in ds003029. The primary hypothesis was not supported.

**Figure 5.**
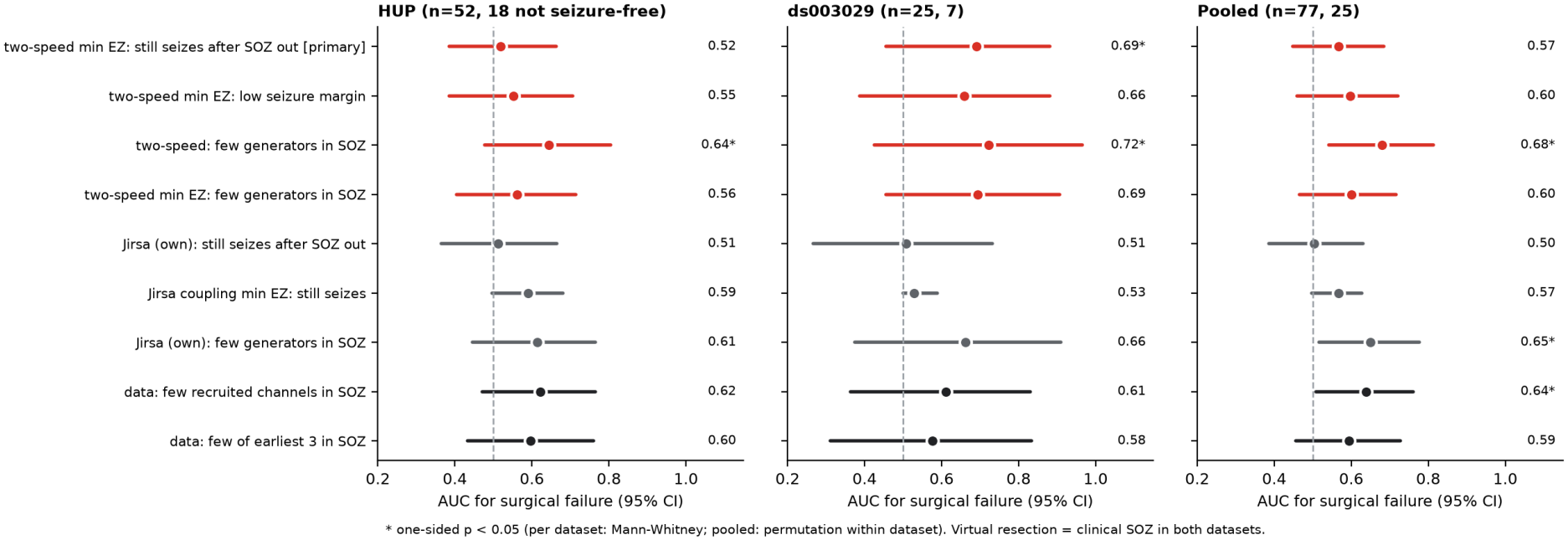
Surgical outcome after virtual removal of the SOZ. AUC for failure (Engel II–IV or “F”) with 95% bootstrap intervals per dataset and pooled. First row: the pre-registered primary readout. Values at right; asterisks, one-sided *p <* 0.05 (uncorrected).

**Table 5.** AUC for surgical failure after virtual removal of the SOZ (95% bootstrap CI).

| Readout (failure predicted when…) | HUP (52; 18 F) | ds003029 (25; 7 F) | Pooled (77; 25 F) |
|---|---|---|---|
| Two-speed + min. set still seizes **[primary]** | 0.52 (0.38–0.66) | 0.69 (0.46–0.88)* | 0.57 (0.45–0.68) |
| Two-speed + min. set, low seizure margin | 0.55 (0.38–0.71) | 0.66 (0.39–0.88) | 0.60 (0.46–0.72) |
| **Two-speed: few generators in SOZ** | 0.64 (0.48–0.80)* | 0.72 (0.43–0.96)* | **0.68 (0.54–0.81)\*** |
| Two-speed + min. set: few generators in SOZ | 0.56 (0.40–0.71) | 0.69 (0.45–0.91) | 0.60 (0.47–0.72) |
| Slow coupling (own) still seizes | 0.51 (0.37–0.67) | 0.51 (0.27–0.73) | 0.50 (0.39–0.63) |
| Slow coupling + min. set still seizes | 0.59 (0.50–0.68) | 0.53 (0.50–0.59) | 0.57 (0.50–0.63) |
| Slow coupling (own): few generators in SOZ | 0.61 (0.45–0.76) | 0.66 (0.37–0.91) | 0.65 (0.52–0.78)* |
| Data: few recruited channels in SOZ | 0.62 (0.47–0.77) | 0.61 (0.36–0.83) | 0.64 (0.51–0.76)* |
| Data: few of earliest three in SOZ | 0.60 (0.43–0.76) | 0.58 (0.31–0.83) | 0.59 (0.46–0.73) |

F, not seizure-free. \*One-sided *p* < 0.05, uncorrected (Mann–Whitney within each dataset; within-dataset permutation for the pooled column). Nine readouts were tested; after Holm correction none reaches *p* < 0.05 (smallest adjusted value 0.06 one-sided, 0.12 two-sided; Supplementary Table S2).

Among secondary readouts, a low fraction of two-speed generators (full fit) in the SOZ came first: pooled AUC 0.68 (0.54–0.81; *p* = 0.008), 0.64 in HUP (*p* = 0.04) and 0.72 in ds003029 (*p* = 0.04), the only readout above 0.6 in both datasets. Next came the same readout from slow coupling at its own settings (0.65; *p* = 0.04) and the data rule based on recruited channels in the SOZ (0.64; *p* = 0.05). With Holm correction over the nine readouts its adjusted *p* was 0.06 one-sided and 0.12 two-sided, and no readout survived (Supplementary Table S2). At a SOZ fraction below 0.5 it had sensitivity 0.68, specificity 0.62, positive predictive value 0.46 and negative predictive value 0.80; its precision–recall AUC was 0.54 against a base rate of 0.32, and its Brier score 0.209 against 0.219 for predicting the base rate for everyone. By paired bootstrap the two-speed readout led the data rule by +0.04 (95% CI *−*0.11 to +0.19) and slow coupling by +0.03 (*−*0.10 to +0.16); neither lead is distinguishable from zero. The slow-coupling version of “still seizes after SOZ removal” was at chance (0.50).

### 3.5 Next seizure: copying the previous seizure was not beaten

In HUP (28 patients; Fig. 6a) the median error on the unseen seizure was 4.59 s for copying. Slow coupling after the minimal-set search was a little lower, 4.43 s, but better than copying in only 10 patients and worse in 18 (*p* = 0.053). The two-speed model after the minimal-set search reached 5.04 s, worse than slow coupling (25 of 28 patients; *p* = 0.0001) and than copying (24 of 28; *p* = 0.0001). Split into its parts, copying was not beaten on any of them: which channels were recruited (F1 0.91 for copying, 0.88 for slow coupling and 0.87 for the two-speed model, both *p ≤* 0.001), recruitment order (Spearman *ρ* 0.76, 0.77 and 0.64; two-speed worse, *p <* 0.001), and timing.

**Figure 6.**
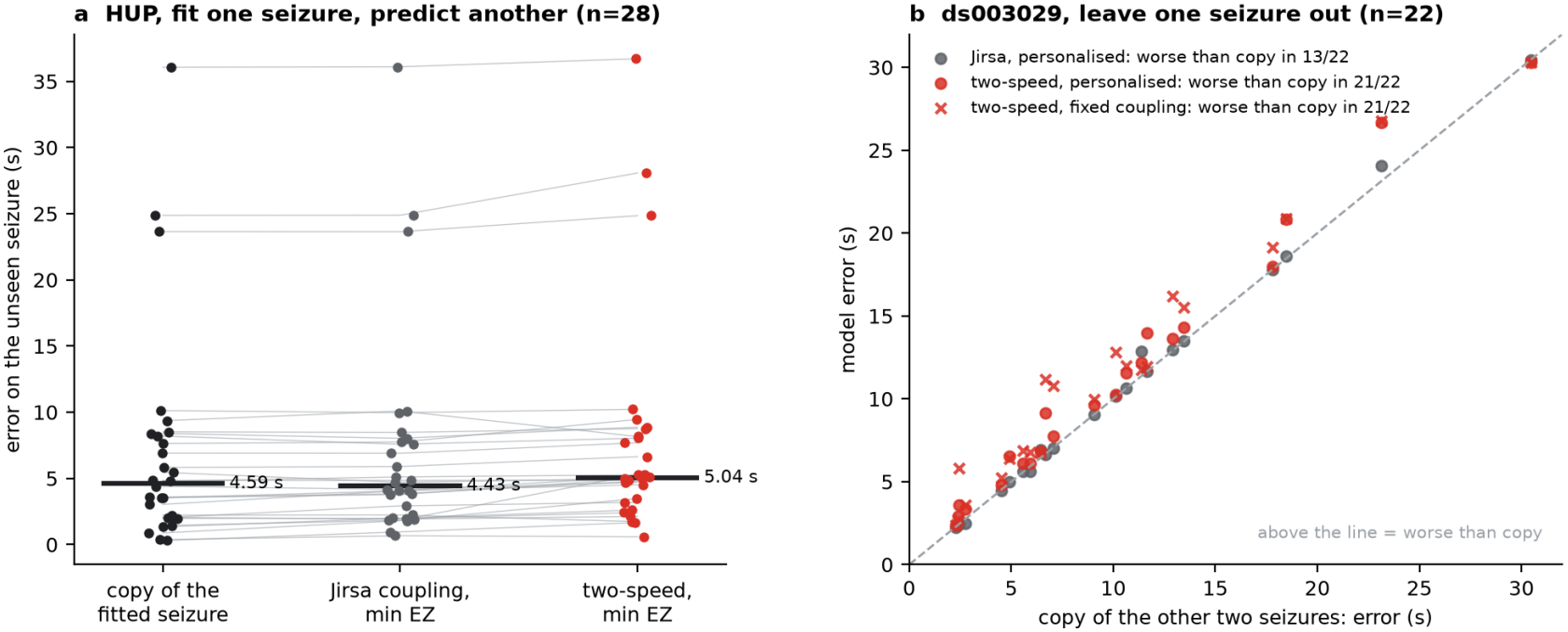
Predicting an unseen seizure. (a) HUP: one seizure fitted, the other predicted; lines join the same patient; bars are medians. (b) ds003029: leave-one-seizure-out prediction with coupling chosen on a validation seizure. Points above the diagonal: the model did worse than copying the patient’s other two seizures.

In ds003029 (22 patients; Table 6; Fig. 6b), choosing the coupling per patient improved the two-speed model over its fixed version in 17 of 22 patients (*p* = 0.007), but not enough: median error 9.38 s against 8.06 s for copying, worse in 21 of 22. Personalised slow coupling was indistinguishable from copying (8.03 s; better in 9, worse in 13; *p* = 0.29). Given the choice, most patients took the weakest fast coupling offered (*K*_f_ = 2 in 37 of 66 rotations).

**Table 6.** Error in predicting the held-out seizure in ds003029 (*n* = 22).

| Method | Error (s) | Better / worse than copy | *p* |
|---|---|---|---|
| Copy (mean of the other two seizures) | 8.06 | – | – |
| Slow coupling, personalised | 8.03 | 9 / 13 | 0.29 |
| Slow coupling, fixed | 8.05 | – | – |
| Two-speed, personalised | 9.38 | 1 / 21 | < 0.001 |
| Two-speed, fixed | 10.98 | 1 / 21<sup>a</sup> | < 0.001 |

Median over patients of the mean absolute delay error on the held-out seizure; *p* from paired Wilcoxon tests.
<sup>a</sup> Compared with the fixed slow coupling.

### 3.6 Robustness to pipeline choices

Figure 7 and Table 7 show the 22 variants next to the main fit. Some results moved and some did not.

**Figure 7.**
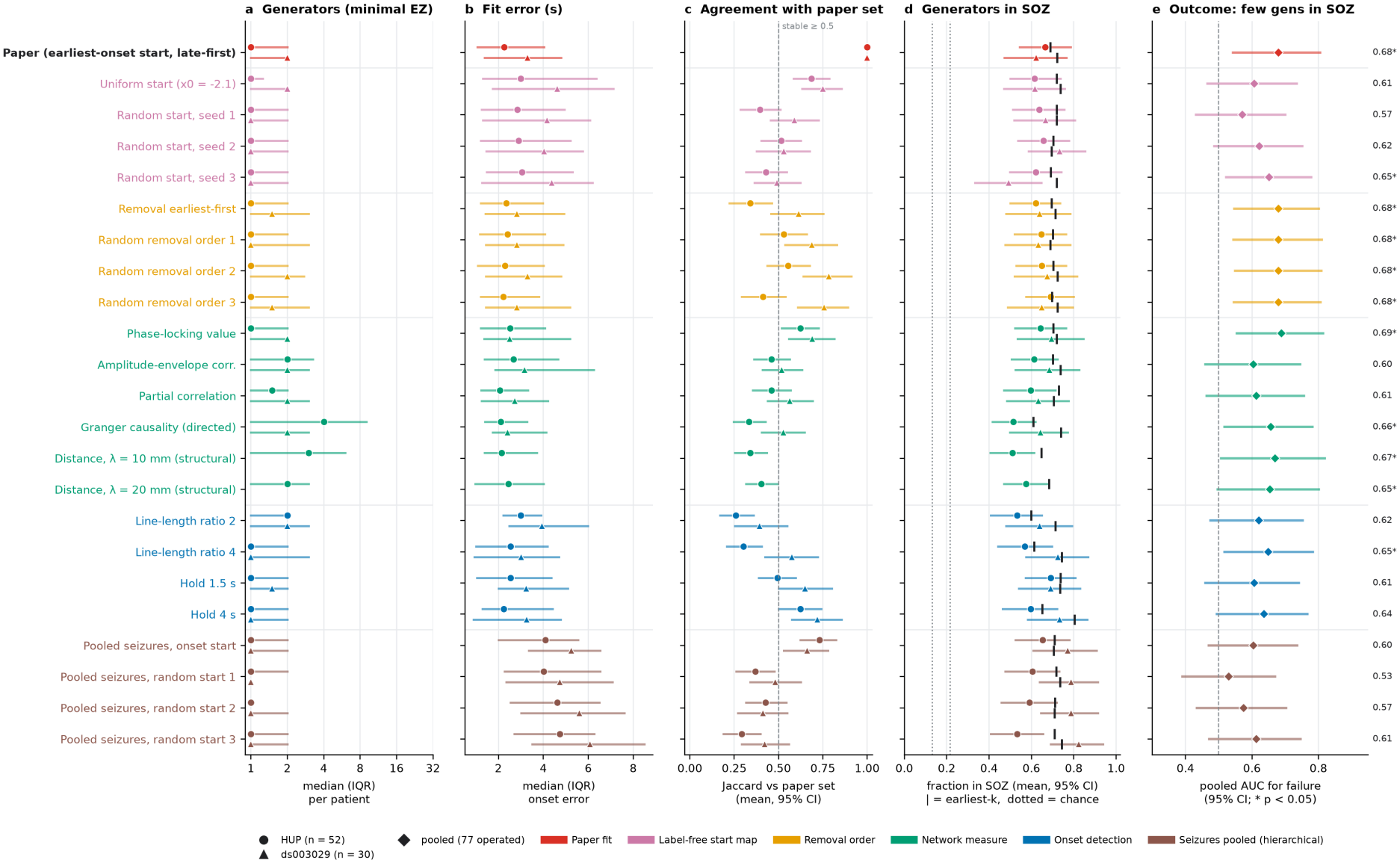
Robustness of the two-speed results to 22 changes in the pipeline. Each row is one variant (colour = family); circles, HUP; triangles, ds003029; diamonds, both datasets pooled. (a) Minimal-set generators per patient (median and IQR). (b) Onset error of the minimal-set fit. (c) Jaccard similarity between the variant’s generators and those of the main fit (mean, 95% CI); dashed line, the pre-stated stability level. (d) Fraction of generators in the SOZ (mean, 95% CI); black tick, the same number of earliest-onset channels; dotted lines, chance. (e) Pooled AUC for failure of “few full-fit generators in the SOZ” (95% CI); values at right, asterisk *p <* 0.05. Distance networks use HUP only.

**Table 7.** Robustness summary: medians per patient for generators and error, mean Jaccard with the main generator set, and mean SOZ fraction for the model against the same number of earliest-onset channels.

|  | HUP (*n* = 52) |  |  |  | ds003029 (*n* = 30) |  |  |  | Pooled |
| Variant | Gens | Err (s) | Jacc. | SOZ / early | Gens | Err (s) | Jacc. | SOZ / early | AUC |
|---|---|---|---|---|---|---|---|---|---|
| Paper fit | 1 | 2.3 | 1.00 | 0.66 / 0.69 | 2 | 3.3 | 1.00 | 0.62 / 0.72 | 0.68 (0.54–0.80)* |
| Uniform start (*x*<sub>0</sub> = −2.1) | 1 | 3.0 | 0.69 | 0.62 / 0.72 | 2 | 4.6 | 0.75 | 0.62 / 0.74 | 0.61 (0.47–0.73) |
| Random start, seed 1 | 1 | 2.8 | 0.40 | 0.64 / 0.72 | 1 | 4.2 | 0.59 | 0.67 / 0.72 | 0.57 (0.43–0.70) |
| Random start, seed 2 | 1 | 2.9 | 0.52 | 0.66 / 0.70 | 1 | 4.0 | 0.53 | 0.73 / 0.70 | 0.62 (0.49–0.75) |
| Random start, seed 3 | 1 | 3.1 | 0.43 | 0.62 / 0.69 | 1 | 4.4 | 0.49 | 0.49 / 0.72 | 0.65 (0.52–0.78)* |
| Removal earliest-first | 1 | 2.4 | 0.34 | 0.62 / 0.70 | 1.5 | 2.8 | 0.61 | 0.64 / 0.71 | 0.68 (0.55–0.80)* |
| Random removal order 1 | 1 | 2.4 | 0.53 | 0.65 / 0.70 | 1 | 2.8 | 0.69 | 0.63 / 0.69 | 0.68 (0.54–0.81)* |
| Random removal order 2 | 1 | 2.3 | 0.55 | 0.65 / 0.70 | 2 | 3.3 | 0.78 | 0.67 / 0.72 | 0.68 (0.55–0.81)* |
| Random removal order 3 | 1 | 2.2 | 0.41 | 0.69 / 0.70 | 1.5 | 2.8 | 0.76 | 0.65 / 0.72 | 0.68 (0.54–0.81)* |
| Phase-locking value | 1 | 2.5 | 0.62 | 0.64 / 0.70 | 2 | 2.5 | 0.69 | 0.70 / 0.72 | 0.69 (0.55–0.81)* |
| Amplitude-envelope corr. | 2 | 2.7 | 0.46 | 0.61 / 0.70 | 2 | 3.2 | 0.52 | 0.68 / 0.74 | 0.60 (0.46–0.74) |
| Partial correlation | 1.5 | 2.1 | 0.46 | 0.60 / 0.73 | 2 | 2.7 | 0.56 | 0.63 / 0.70 | 0.61 (0.46–0.76) |
| Granger causality (directed) | 4 | 2.1 | 0.33 | 0.52 / 0.61 | 2 | 2.4 | 0.53 | 0.64 / 0.74 | 0.66 (0.52–0.78)* |
| Distance, *λ* = 10 mm (structural) | 3 | 2.1 | 0.34 | 0.51 / 0.65 |  |  |  |  | 0.67 (0.51–0.82)* |
| Distance, *λ* = 20 mm (structural) | 2 | 2.4 | 0.40 | 0.58 / 0.68 |  |  |  |  | 0.65 (0.50–0.80)* |
| Line-length ratio 2 | 2 | 3.0 | 0.26 | 0.53 / 0.60 | 2 | 3.9 | 0.39 | 0.64 / 0.71 | 0.62 (0.48–0.75) |
| Line-length ratio 4 | 1 | 2.5 | 0.30 | 0.57 / 0.61 | 1 | 3.0 | 0.57 | 0.72 / 0.74 | 0.65 (0.52–0.78)* |
| Hold 1.5 s | 1 | 2.5 | 0.49 | 0.69 / 0.74 | 1.5 | 3.2 | 0.65 | 0.69 / 0.73 | 0.61 (0.46–0.74) |
| Hold 4 s | 1 | 2.2 | 0.62 | 0.60 / 0.65 | 1 | 3.2 | 0.72 | 0.73 / 0.80 | 0.64 (0.49–0.77) |
| Pooled seizures, onset start | 1 | 4.1 | 0.73 | 0.65 / 0.71 | 1 | 5.2 | 0.66 | 0.77 / 0.70 | 0.60 (0.47–0.74) |
| Pooled seizures, random start 1 | 1 | 4.0 | 0.37 | 0.60 / 0.72 | 1 | 4.7 | 0.48 | 0.79 / 0.74 | 0.53 (0.39–0.67) |
| Pooled seizures, random start 2 | 1 | 4.6 | 0.43 | 0.59 / 0.71 | 1 | 5.6 | 0.41 | 0.79 / 0.71 | 0.57 (0.43–0.70) |
| Pooled seizures, random start 3 | 1 | 4.7 | 0.29 | 0.53 / 0.71 | 1 | 6.1 | 0.42 | 0.82 / 0.74 | 0.61 (0.47–0.75) |

Err, onset error of the minimal-set fit (s). AUC: pooled AUC for failure of “few full-fit generators in the SOZ” (95% bootstrap CI); \*permutation *p* < 0.05. Distance networks: HUP only (*n* = 52 in the AUC column).

The number of generators hardly changed. The median stayed at 1 or 2 in every variant except two networks in HUP: Granger causality (median 4) and the 10 mm distance network (3). The full fits kept more generators than the minimal ones throughout, as in the main analysis.

SOZ overlap did not depend on the onset-informed start. With uniform or random start maps the fraction of generators in the SOZ was 0.62–0.66 in HUP (chance 0.13) and 0.49–0.73 in ds003029 (chance 0.21), far from the pre-stated level that would have attributed the result to the start map. Label-free starts did cost fit quality (median error 2.8–3.1 s in HUP and 4.0–4.6 s in ds003029, against 2.3 and 3.3 s). The model never beat the earliest-*k* channels in any variant (smallest one-sided *p* = 0.10).

The generator sets themselves were not stable. In HUP the median Jaccard similarity with the main set fell below 0.5 in 13 of 22 variants and reached 0 for earliest-first removal and for a detection ratio of 2. In ds003029 it fell below 0.5 in 4 of 19 variants. Changing only the removal order of the greedy search was enough to change the set in many patients (median Jaccard 0–0.83 in HUP across the four orders).

The directed network gave the closest fit of any network in ds003029 (2.41 against 3.29 s for the main fit) and a slightly closer fit in HUP (2.11 against 2.26 s). In HUP it did so with more generators and a lower SOZ fraction (0.52). The distance networks fitted about as well as the main network (2.1–2.4 s) with 2–3 generators and SOZ fractions of 0.51–0.58. Partial correlation also lowered the fit error in both datasets (2.06 and 2.73 s).

The outcome readout was the least robust result. Its AUC kept the same direction in every variant (0.53–0.69) but stayed significant only with the other removal orders (which leave the full fit unchanged), phase locking, Granger causality, both distance networks, one random start and a detection ratio of 4. It was lost with the uniform start, two of three random starts, amplitude-envelope and partial correlation, three of four detection settings and all hierarchical fits.

### 3.7 Identifiability and seizure-to-seizure variation

Equally good fits with different generators were common (Fig. 8a). In HUP, a variant reached a fit within 1 s of the main fit with a largely different set (Jaccard *<* 0.5) in 10–40% of patients under label-free starts and in 46–65% under other removal orders; in ds003029 the shares were 10–33% and 20–40%. The recorded recruitment times often do not pin down which contacts are generators, even when they constrain how many there are.

**Figure 8.**
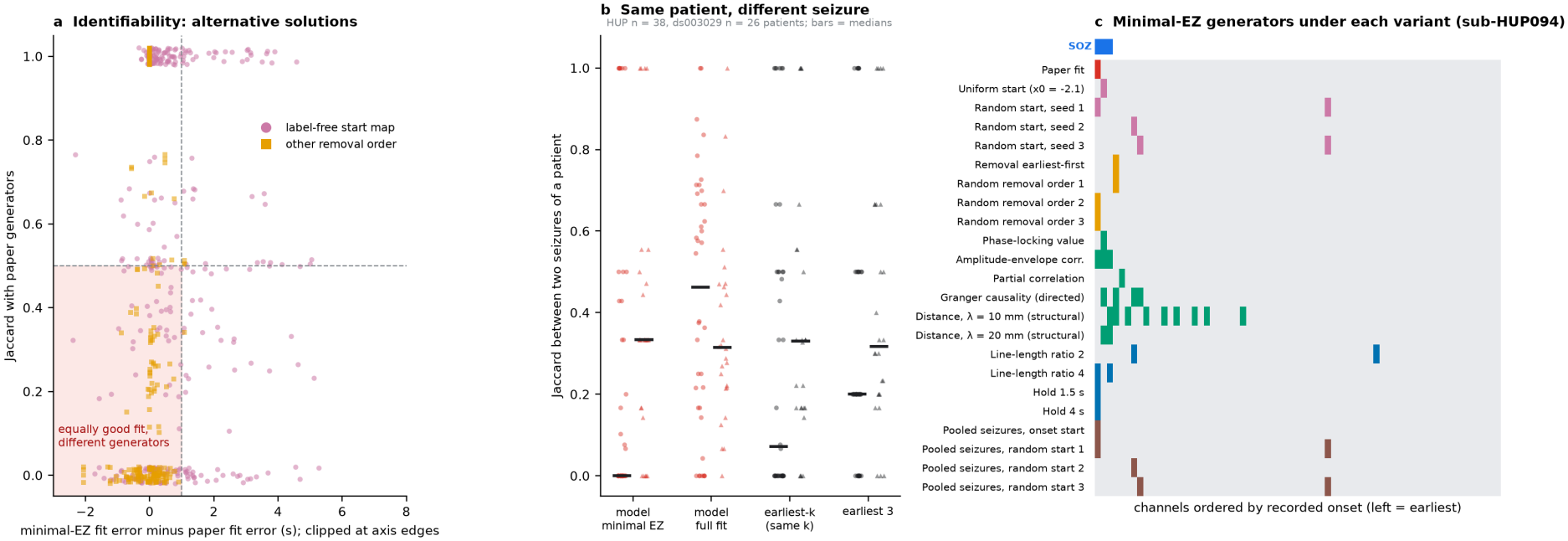
Identifiability and seizure-to-seizure stability. (a) Each point is a patient under a label-free start (circles) or another removal order (squares): difference in fit error from the main fit against Jaccard with the main generator set. The shaded corner holds fits that are as good as the main one but use different generators. (b) Jaccard between generator sets fitted separately to two seizures of the same patient (circles, HUP; triangles, ds003029; bars, medians), for the model and for the earliest-onset channels. (c) Minimal-set generators of sub-HUP094 under every variant; channels ordered by recorded onset; blue strip, clinical SOZ.

Seizures of the same patient gave different generators as well (Fig. 8b; 38 HUP and 26 ds003029 patients). The median Jaccard between per-seizure minimal-set sets was 0 in HUP and 0.29 in ds003029; for the full fits it was 0.46 and 0.33. The earliest-onset channels were not more stable (0.07 and 0.33 for the same number of channels; 0.20 and 0.50 for the three earliest).

Figure 8c shows one patient, sub-HUP094, under every variant: the generator moves among the first few recorded channels and sometimes to a late one.

### 3.8 Fitting seizures jointly does not fix identifiability

If generator sets differ because each seizure is noisy, fitting all seizures together should make them more reproducible. It did not (Fig. 9a). In the pre-stated test over 68 patients, the median Jaccard between fits from the main and random start maps was 0.44 for single fits and 0.48 for hierarchical fits, with 23 patients better and 23 worse (*p* = 0.35). HUP showed no change (0.34 against 0.33; *p* = 0.73). ds003029 moved in the expected direction (0.50 against 0.67; 12 better, 7 worse; *p* = 0.10) without reaching significance.

**Figure 9.**
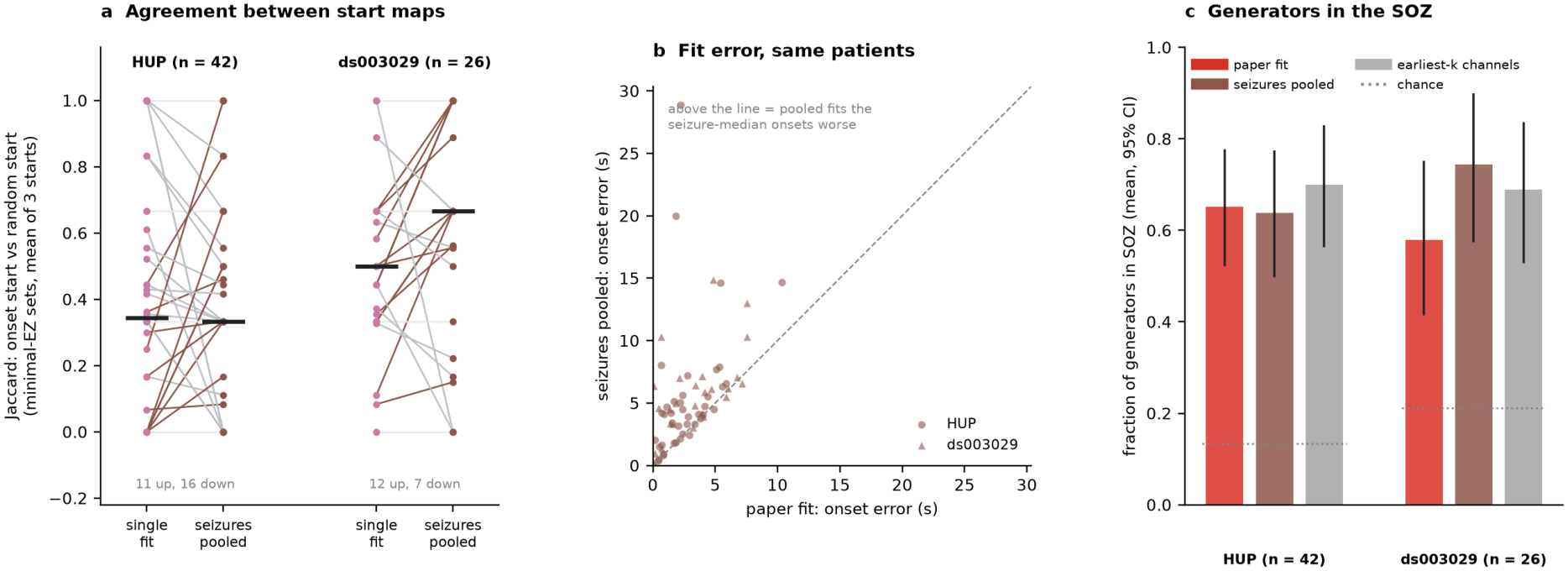
Hierarchical fit across seizures (patients with at least two seizures). (a) Jaccard between minimal-set sets fitted from the main start map and from random start maps (mean of three), for single fits and hierarchical fits; lines join the same patient (brown, higher after pooling); bars, medians. (b) Onset error of the hierarchical patient-level map against the main fit. (c) Mean fraction of generators in the SOZ (95% CI) for the main fit, the hierarchical fit and the earliest-onset channels; dotted lines, chance.

The hierarchical patient-level map fitted the seizure-median recruitment times less closely (median 4.1 against 2.3 s in HUP; Fig. 9b), which is expected for a compromise across seizures. Its SOZ fraction was similar to the main fit in HUP (0.65) and higher in ds003029 (0.77–0.82 across starts, against 0.70–0.74 for earliest-*k*; smallest *p* = 0.10; Fig. 9c). Its outcome AUC was 0.53–0.61, not significant.

### 3.9 The number of generators depends on the form of the coupling

The count of one or two generators was not forced by the data (Fig. 10a,b; Supplementary Table S3). Several changes to the fast term fitted the recorded onsets as well as the main model or slightly better, yet needed more generators: linear coupling with *K*_f_ = 0.3 (median 15 generators; error 0.36 s lower, *p* = 0.005), linear coupling with *K*_f_ = 3 (3; 0.24 s lower), a ceiling of 0.5 (3; 1.0 s lower) and a soft activation (4; 0.56 s lower). Only a higher ceiling kept one generator, and it fitted much worse (8.9 s higher). Step-like activation reproduced the main fits (same generators, error difference 0.01 s, *p* = 0.91), which checks the refitting pipeline. The generator sets of the other variants overlapped little with the main set (median Jaccard 0.11–0.67). In every variant the model’s generators were no more often in the SOZ than the same number of earliest-onset channels (one-sided *p ≥* 0.50), and the outcome readout kept a similar size (pooled AUC 0.63–0.70; Supplementary Table S3).

**Figure 10.**
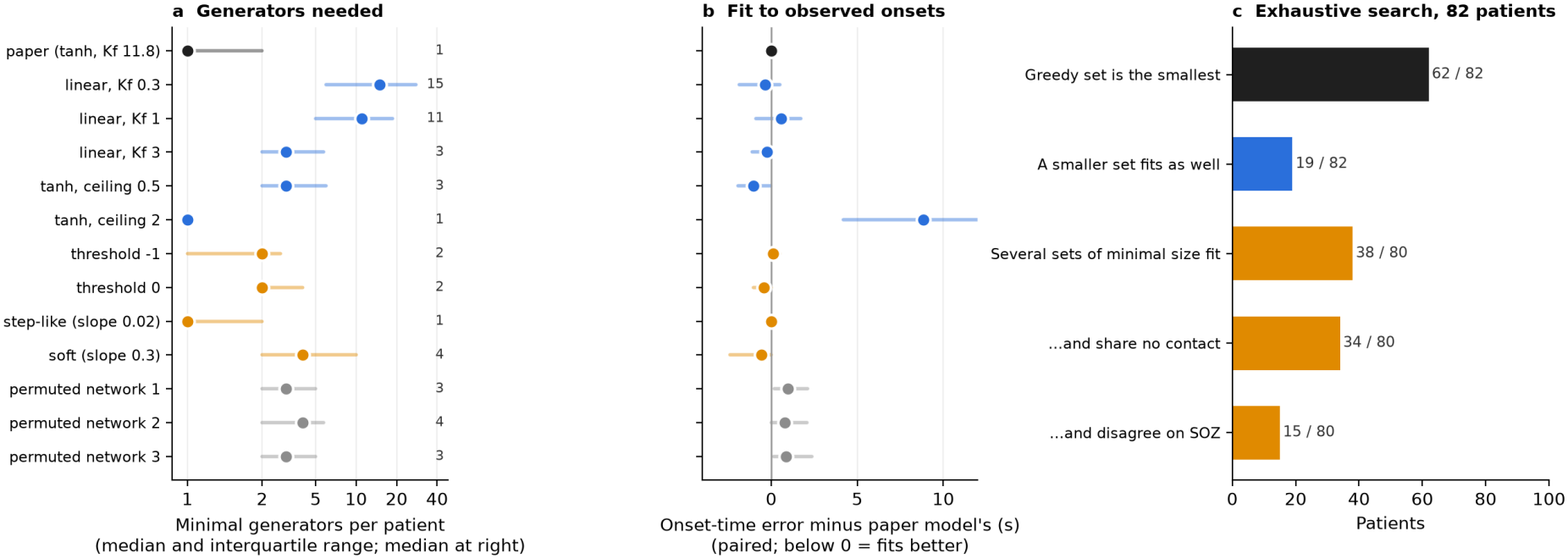
Model form, network and search checks (82 patients). (a) Minimal-set generators per patient under each variant (median and interquartile range). (b) Paired difference in onset-time error from the main model (median and interquartile range; below zero, a closer fit). Blue, coupling form; orange, activation; grey, networks with shuffled contact labels. (c) Exhaustive search over subsets of the full-fit generators: patients in whom the greedy set was the smallest, in whom a smaller set fitted as well, and in whom several sets of the minimal size fitted equally well, with no contact in common, or with different overlap with the SOZ.

The measured network carried information about spread. With shuffled contact labels the fit was worse in 61–64 of 80 patients (median 0.8–1.0 s, *p <* 0.001 for each seed), more generators were needed (median 3–4), and the outcome AUC fell to 0.58–0.63.

### 3.10 Exhaustive search for the minimal set

The greedy search usually found the smallest set but not a unique one (Fig. 10c). It returned the smallest feasible set in 62 of 82 patients; in 19 a smaller set existed, by one generator in 14 of them, and one patient was undetermined. The greedy set re-tested as feasible in all 78 patients where it was evaluated. In 38 of 80 patients several sets of the minimal size fitted equally well; in 34 of these no contact was common to all of them, and in 15 the equally good sets differed in their overlap with the SOZ (in most of these, one set lay entirely inside the SOZ and another entirely outside). The search covered only subsets of the full-fit generators, so it can only understate the number of alternatives.

### 3.11 Overview

Table 8 collects the comparisons. Against slow coupling the two-speed model is sparser, keeps the excitability map in clinical order and places more generators in the SOZ. Against data-only rules it tied or lost on every clinical question. The robustness analyses support the first group of results and weaken the outcome result. The model checks add that the small number of generators is a property of the chosen coupling, not of the data.

**Table 8.** Is the two-speed model better, and does it hold?

| Question | Against slow coupling | Against data-only baselines | Across variants |
|---|---|---|---|
| Excitabilities in clinical order | yes | – | – |
| Generators per seizure | yes (1–3 *vs* 7.5–27.5) | – | median 1–2 in 22 pipeline variants (3–4 with two networks in HUP); 3–15 with other coupling forms that fit as well |
| In-sample timing accuracy | no (traded for fewer generators) | – | best with Granger and partial correlation |
| Which contacts are generators | – | – | not identifiable (6–65% equally good alternatives in HUP; several equally good minimal sets in 38 of 80 patients) |
| Generators in the SOZ | yes (0.62–0.66 *vs* 0.37–0.41) | no (earliest onset 0.69–0.72) | far above chance in all; never above earliest onset |
| Resected channels, seizure-free | no (0.70–0.71 *vs* 0.73–0.74) | no (SOZ 0.78, earliest onset 0.74) | – |
| Surgical outcome, pooled | first, +0.03 (n.s.) | first, +0.04 (n.s.) | same direction; significant in 10 of 22; none after Holm correction |
| Next seizure | no | no | – |

## 4 Discussion

### 4.1 Principal findings

Fast coupling changed how the Epileptor network accounts for a seizure. With slow coupling alone, the timing was matched by making most recruited channels independent generators, 61 of 67 in the example patient and a median of 25–32 per patient at contact scale. Each channel then seized by its own excitability, not because its neighbours drew it in. The two-speed model accounted for the same spread with one or two generators and recruitment through the network, with excitabilities in clinical order, and its generators fell in the SOZ nearly twice as often. As an account of where a seizure starts and how it spreads, this is closer to how clinicians and experimentalists describe a focus.

It did not lead to better clinical predictions. In 82 patients from five centres the earliest-onset channels localised the SOZ at least as well, copying the previous seizure predicted the next one better, and the pre-specified outcome predictor failed in the replication cohort (HUP AUC 0.52). The best outcome readout (AUC 0.68) led the best data rule by 0.04, with a confidence interval that included zero, and the robustness analyses show that this readout depends on pipeline choices.

The robustness analyses separate what the model says reliably from what it does not. How many generators a seizure needs, and that they lie mostly in the SOZ, held under every start map, removal order, network and detection setting we tried, including starts that carried no onset information at all. Which contacts the generators are did not hold. For a large share of patients several quite different generator sets fit the recruitment times equally well, and the set the method returns depends on where the fit starts, on the order of the greedy search, on the detection threshold and on the seizure. The count itself, however, comes from the model rather than the recording. Linear or less saturating fast coupling fitted the same onsets as well with 3–15 generators, so the two-speed model with *U*_max_ = 1 and *K*_f_ = 11.8 is the most parsimonious of several adequate accounts, not the one the data select. We think the honest reading is that the model gives a parsimonious account and a rough location, and that neither the number of generators nor a contact-level “this is the EZ” should be taken from a single fit.

### 4.2 Why the generators are not identifiable

Recruitment times are a thin description of a seizure: one number per channel, often with ties, and a few seconds of noise between seizures. With fast coupling a channel that seizes early can be either a generator or a neighbour recruited within a second or two. Within the 1 s tolerance of the minimal-set search these explanations are often indistinguishable, so the search ends wherever its order leads it. Pooling seizures did not help on the whole, probably because per-seizure differences in HUP are not noise around one set of generators. Seizures of the same patient genuinely begin in different places, as the low cross-seizure agreement of the earliest-onset channels themselves shows. Data that carry more information about the source, such as high-frequency activity at onset, responses to stimulation or the spatial shape of the onset rather than its timing alone, are more likely to make generators identifiable than a better search over the same times. The exhaustive search confirms that the ambiguity is in the data, not only in the greedy search.

Full Bayesian inference [6, 7, 10] or simulation-based inference [8] would quantify the ambiguity properly, but with recruitment times alone it cannot remove it.

### 4.3 Why the baselines are hard to beat

In both datasets the SOZ is, by clinical practice, the set of contacts involved earliest. Li et al. [16] state this definition, and the HUP annotations follow the same practice. Earliest onset is therefore close to the label by construction, and a model fitted to the same recruitment times cannot be expected to beat it against that label. Matching it is the most it can do. Resected channels in seizure-free patients are a less circular target, but there too every model scored 0.70–0.74, below the SOZ itself (0.78), as one would expect when the resection was planned from the SOZ. A target that could favour a model would need independent information, for example the resection cavity on post-operative imaging, or outcomes in patients whose resection departed from the SOZ.

Variation between seizures limits the next-seizure question. Seizures of the same patient differed by 4.6 s (HUP) to 8 s (ds003029) per channel on average. Copying a seizure is already an unbiased guess at the next one. Slow coupling matched copying because, with a generator at almost every channel, it can memorise the fitted seizure. The two-speed model, with a few generators, cannot. Our hierarchical fit was a first attempt at modelling the variation explicitly. It shrank seizure maps towards a common one but did not model where the variation comes from; a per-seizure change in excitability or in the state of inhibition would be a more physiological next step.

With 25 failures the pooled test can detect a difference in AUC of about 0.15 between two predictors, not the 0.03–0.04 we saw. The best readout pointed the same way in both datasets and in all 22 variants, which keeps it a candidate for a confirmatory study, but in its current form it is not a finding. At its observed AUC of 0.68 such a study would need about 92 patients with the same failure rate for 80% power; the primary readout would need about 670.

### 4.4 Relation to previous work

Proix et al. [22] showed that slow permittivity coupling explains the slow recruitment of distant regions, and the VEP rests on that result [13]. We do not contradict it. When the network is fitted to iEEG recruitment times, slow coupling alone reproduces the timing only by giving up the clinical meaning of the excitability map, and a fast term restores it.

Wang et al. [31] found that the part of the VEP-estimated EZ left in place separated seizure-free from non-seizure-free patients much more clearly than any readout here (false-discovery rates 0.03 and 0.41). Their pipeline differs from mine in ways that could matter: patient-specific diffusion MRI, a 162-region parcellation, Bayesian inference, and stereo-EEG with stimulation at a single centre. Our models used a normative connectome or pre-ictal functional connectivity, and most patients had laser ablation or electrocorticography. We did not run the full VEP pipeline on these cohorts, because they lack the structural MRI and diffusion imaging it needs; the slow coupling in this paper is the VEP network engine with its original coupling, fitted the same way as the two-speed model, not the full VEP. A head-to-head comparison would need a cohort with imaging, iEEG and resection lists. Other model-based studies have related estimated epileptogenicity to clinical labels and outcome [4, 21, 28], and virtual brain models in epilepsy are now being tested prospectively [11, 32]. The Bayesian VEP work also reports how strongly priors shape the inferred map [7]; the non-uniqueness found here is the contact-level, fast-coupling counterpart of that problem.

Kini et al. [15] found that virtual resection of synchronising regions predicted outcome in HUP. With our contact-level pipeline and onset definition, the change in synchronizability did not separate outcomes (AUC 0.45). Li et al. [16] reported that neural fragility of the SOZ separated outcomes; we did not recompute fragility. Lopez-Sola et al. [19] also fitted excitability on connectivity derived from stereo-EEG. We are not aware of a previous report of this particular combination (fast saturating coupling in an Epileptor network, a contact-level network from pre-ictal correlation, a minimal-set search, and comparison with data-only baselines in two public cohorts), although we did not do a systematic literature search.

### 4.5 Limitations

The fast term is phenomenological (Section 2.4), and its form determines the number of generators (Section 3.9); we tested nine alternatives with one global gain, not an explicit excitatory–inhibitory model or contact-specific coupling. Excitation and inhibition are folded into *x*_0_ and one global *K*_f_, so the model cannot say whether a contact seizes because it is intrinsically excitable or because its inhibition is weak, and it assumes the same coupling strength everywhere. The models are not the full VEP: no patient-specific structural connectome, no Bayesian inference, and point estimates from a fixed-point rule rather than posterior distributions. Our structural test used inter-contact distance in HUP only, a crude stand-in for anatomy.

iEEG samples a small part of the brain. The model can only place generators on recorded contacts, so a generator outside the implanted region will appear as an early recorded contact. A planned test for a hidden, unsampled generator was negative (*p* = 0.15), but with this design such a generator would be hard to detect. In the pooled outcome test the virtual resection was the SOZ, because ds003029 has no resection lists; this assumes the SOZ lay within the resection.

The analysis plans were time-stamped in the notebooks before each test and are released with the code, but they were not publicly registered in advance. The pooled primary predictor was chosen after the ds003029 result was known, which is why HUP alone serves as the replication. The model checks of Section 2.10 had no pre-stated criteria. Nine outcome readouts and five localisation comparisons were reported, and the best outcome readout does not survive correction for multiple comparisons. The cohorts are mixed: HUP combines laser ablation (27) with resection (29), and ds003029 combines electrocorticography and stereo-EEG from four centres, three of which contributed few failures. The region-scale comparison with the tvb-epilepsy mapping and with an inhibitory restraint rests on one patient with a normative connectome.

### 4.6 Recommendations

When a virtual-patient model is put forward as a clinical tool, we suggest reporting, on the same patients, earliest-onset localisation, the recruited-channel outcome rule and copy-the-previous-seizure prediction; repeating the fit under other start maps, search orders, networks and detection settings; and stating how often equally good fits disagree on the generators. Resection-based targets in seizure-free patients should be preferred to SOZ labels where they exist. For the two-speed model, “few model generators inside the planned resection predicts failure” could be tested as the single pre-registered primary outcome in a new cohort with resected-contact lists and at least 25–30 failures, against the recruited-channel rule and slow coupling. Before that, the model needs inference with uncertainty and an account of seizure-to-seizure variation that goes beyond shrinkage.

## 5 Conclusion

With fast synaptic coupling the Epileptor network no longer has to turn most recorded channels into generators to reproduce iEEG recruitment. It explains each seizure from one or two generators with excitabilities in clinical order, and its generators overlap the SOZ more than those of slow coupling. These features held across 22 changes to the pipeline, but the number of generators depends on the form of the fast coupling: linear or less saturating coupling fits as well with more generators. The identity of the generators did not: different but equally good generator sets were common, and fitting seizures jointly did not resolve them. On two public multicentre datasets neither model improved on rules applied directly to the recording. Until a virtual-patient model beats such rules on a target that does not depend on how the SOZ is defined, and shows that its generators are identifiable, its clinical claims should be read with caution.

## Supporting information

19 CSV result tables (S01-S19) behind the figures and tables of the manuscript, with a README describing each file and its columns.

## Data Availability

All data produced in the present work are contained in the manuscript and its supplementary material, and are available online at https://github.com/DonafStrange/two-speed-epileptor-reproduction, together with all analysis code, the lists of data files used and download scripts. The source data are publicly available: HUP iEEG (OpenNeuro ds004100, https://doi.org/10.18112/openneuro.ds004100.v1.1.3), Epilepsy-iEEG-Multicenter-Dataset (OpenNeuro ds003029 v1.0.7, https://doi.org/10.18112/openneuro.ds003029.v1.0.7), clinical labels for ds003029 from the supplementary material of Li et al. 2021 (https://doi.org/10.1038/s41593-021-00901-w), the Penn 3T-7T epilepsy dataset (NEMAR nm000454, https://doi.org/10.26275/aosz-hj9u) and the Virtual Epileptic Patient Cohort (EBRAINS, https://doi.org/10.25493/XWG2-S8X).

https://doi.org/10.18112/openneuro.ds003029.v1.0.7

https://doi.org/10.1038/s41593-021-00901-w

https://www.nemar.org/dataset/nm000454

https://doi.org/10.26275/aosz-hj9u

https://doi.org/10.25493/XWG2-S8X

https://github.com/the-virtual-brain/tvb-data

## Data and code availability

The HUP iEEG data are on OpenNeuro, dataset ds004100 (https://doi.org/10.18112/openneuro.ds004100.v1.1.3), and the Epilepsy-iEEG-Multicenter-Dataset on OpenNeuro, dataset ds003029, version 1.0.7 (https://doi.org/10.18112/openneuro.ds003029.v1.0.7), both under CC0. Clinical labels for ds003029 come from the supplementary material of Li et al. [16]. The Penn 3T–7T data are on NEMAR (nm000454) and Pennsieve (https://doi.org/10.26275/aosz-hj9u) under CC-BY-4.0 [9, 20], and the Virtual Epileptic Patient Cohort is on EBRAINS (https://doi.org/10.25493/XWG2-S8X) [3]. All code (network engine, fitting, robustness and scoring scripts, figure scripts), the time-stamped analysis plans (in the notebooks), lists of the data files used and download scripts are available at https://github.com/DonafStrange/two-speed-epileptor-reproduction under the MIT licence.

## Ethics statement

This study used only existing, publicly available, de-identified data. Ethical approval and consent were obtained by the original data collectors. No new data were collected and no participants were contacted.

## Author contributions

A.A. designed the study, carried out the analyses and wrote the manuscript. N.Z.R. provided guidance and support throughout the study. Both authors approved the final manuscript.

## Use of AI tools

An AI assistant (Claude, Anthropic) was used to help write analysis code, produce figures and revise parts of the text. The authors checked the analyses and the manuscript and take full responsibility for the content.

## Acknowledgements

We thank Dr Navaid Zafar Rizvi for his guidance and support throughout this work. We also thank the teams who collected and openly shared the HUP and ds003029 datasets, the developers of The Virtual Brain and tvb-epilepsy.

## Supplementary material

**Table S1.** Analysis plans recorded before each test.

| Test | When recorded | Primary measure | Criterion for support | Result |
|---|---|---|---|---|
| Hidden generator (HUP, 40) | before the run | AUC for failure of an unsampled-generator score | *p* < 0.05 | 0.60, *p* = 0.15; not supported |
| Cross-seizure prediction (HUP, 28) | before the run | two-speed *vs* slow coupling *vs* copy on the unseen seizure | two-speed better than copy | worse (5.04 *vs* 4.59 s); not supported |
| Personalised coupling (ds003029, 22) | 16 Dec 2026, before the run | personalised two-speed *vs* copy | better in most patients, *p* < 0.05 | worse in 21 of 22; not supported |
| Localisation and outcome (ds003029, 30) | 16 Dec 2026, 16:13, before any fit | H1: generators in SOZ exceed earliest *k*; H2: low margin predicts failure | *p* < 0.05 | H1 tie or worse; H2 0.66, *p* = 0.11; not supported |
| Pooled outcome (77) | 16 Dec 2026, 16:47, after ds003029, before any HUP SOZ-removal result | two-speed + minimal set still seizes after SOZ removal | pooled *p* < 0.05 and HUP AUC > 0.5 with *p* < 0.10 | 0.57, *p* = 0.10; HUP 0.52; not supported |
| Robustness (82) | 16 Dec 2026, 18:53 (addenda 18:56 and 21:58), before any run | generators, Jaccard with main set, SOZ *vs* earliest *k*, outcome AUC, identifiability | generators ≤ 3; Jaccard ≥ 0.5; SOZ not within 0.1 of chance | generators held (two exceptions); Jaccard failed in HUP; SOZ held |
| Hierarchical fit (68) | 16 Dec 2026, 21:58, before the run | Jaccard across start maps, pooled *vs* single fits | pooled higher, paired *p* < 0.05 | 0.48 *vs* 0.44, *p* = 0.35; not supported |

**Figure S1.**
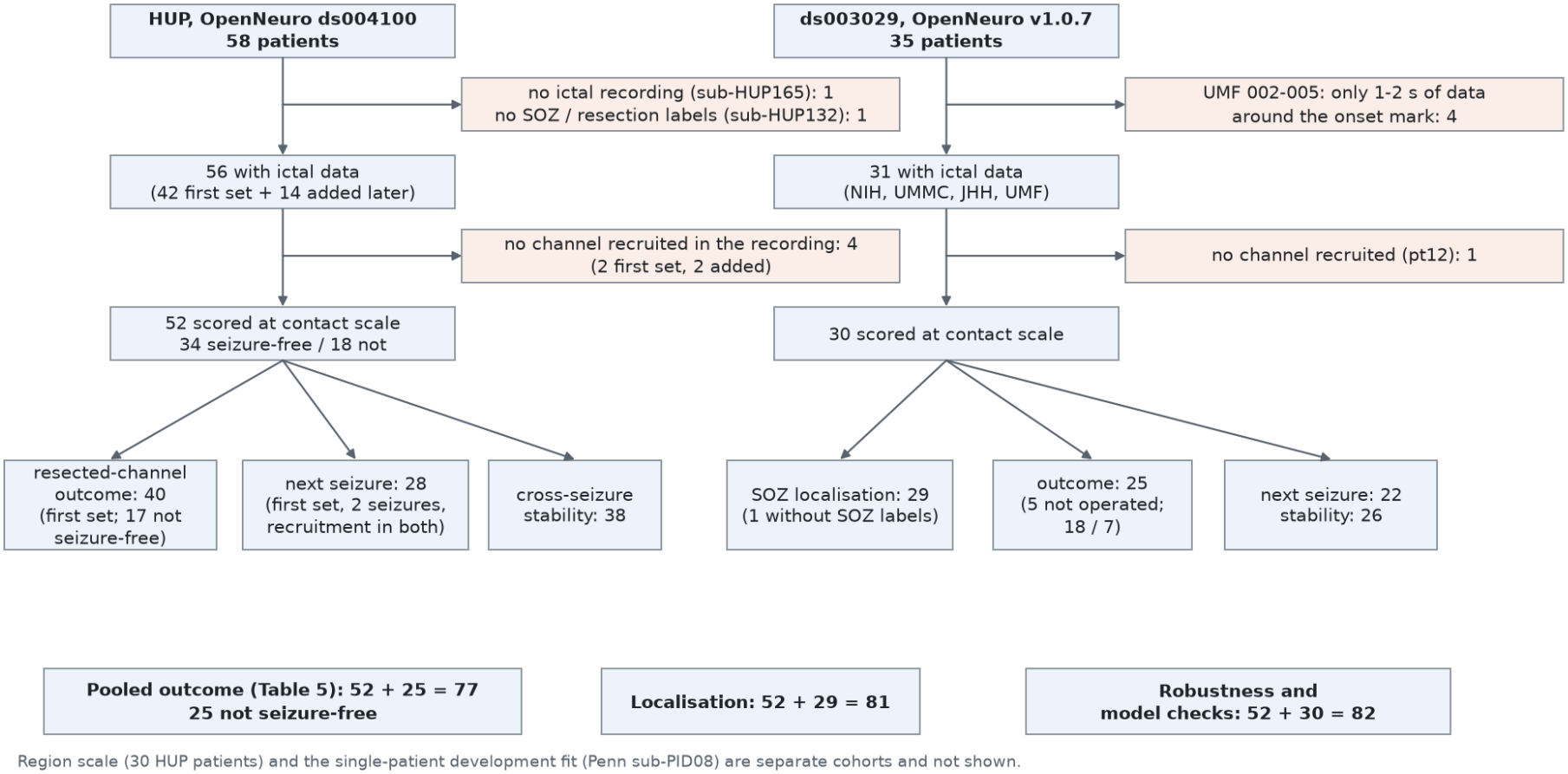
Patient flow from each public release to every analysis, with the reason for each exclusion.

**Table S2.** Pooled outcome readouts (77 patients, 25 not seizure-free): uncorrected and corrected tests, precision–recall, classification at a fixed threshold, Brier score, and sample size for a confirmatory study.

| Readout | AUC | *p*<sub>1</sub> | *p*<sub>2</sub> | *p*<sub>2</sub><sup>Holm</sup> | PR-AUC (base) | Sens | Spec | PPV | NPV | Brier | *n* |
|---|---|---|---|---|---|---|---|---|---|---|---|
| Two-speed + min. set still seizes **[primary]** | 0.57 | 0.100 | 0.235 | 0.723 | 0.36 (0.32) | 0.48 | 0.65 | 0.40 | 0.72 | 0.228 | 669 |
| Two-speed + min. set, low seizure margin | 0.60 | 0.109 | 0.213 | 0.723 | 0.39 (0.32) | 0.60 | 0.50 | 0.37 | 0.72 | 0.223 | 316 |
| Two-speed: few generators in SOZ | 0.68 | 0.007 | 0.013 | 0.116 | 0.54 (0.32) | 0.68 | 0.62 | 0.46 | 0.80 | 0.209 | 92 |
| Two-speed + min. set: few genera-tors in SOZ | 0.60 | 0.050 | 0.099 | 0.680 | 0.39 (0.32) | 0.48 | 0.69 | 0.43 | 0.73 | 0.225 | 302 |
| Slow coupling (own) still seizes | 0.50 | 0.433 | 0.876 | 0.876 | 0.33 (0.32) | 0.44 | 0.60 | 0.34 | 0.69 | 0.231 | – |
| Slow coupling + min. set still seizes | 0.57 | 0.077 | 0.142 | 0.710 | 0.36 (0.32) | 0.96 | 0.17 | 0.36 | 0.90 | 0.221 | 677 |
| Slow coupling (own): few generators in SOZ | 0.65 | 0.036 | 0.069 | 0.550 | 0.49 (0.32) | 0.72 | 0.44 | 0.38 | 0.77 | 0.217 | 133 |
| Data: few recruited channels in SOZ | 0.64 | 0.048 | 0.097 | 0.680 | 0.42 (0.32) | 0.92 | 0.33 | 0.40 | 0.89 | 0.215 | 156 |
| Data: few of earliest three in SOZ | 0.59 | 0.092 | 0.181 | 0.723 | 0.40 (0.32) | 0.40 | 0.73 | 0.42 | 0.72 | 0.224 | 337 |

*p*<sub>1</sub>, *p*<sub>2</sub>: one- and two-sided within-dataset permutation *p* (10 000 permutations, re-run, so the third decimal can differ from Table 5); *p*<sub>2</sub><sup>Holm</sup>: Holm-adjusted over the nine readouts. PR-AUC, precision–recall AUC (base rate in brackets). Threshold: the binary readout itself, SOZ fraction below 0.5, or the median seizure margin. Brier: leave-one-out logistic model (base-rate Brier 0.219). *n*: patients needed for 80% power at the observed AUC (two-sided *α* = 0.05); –, AUC at chance.

**Table S3.**
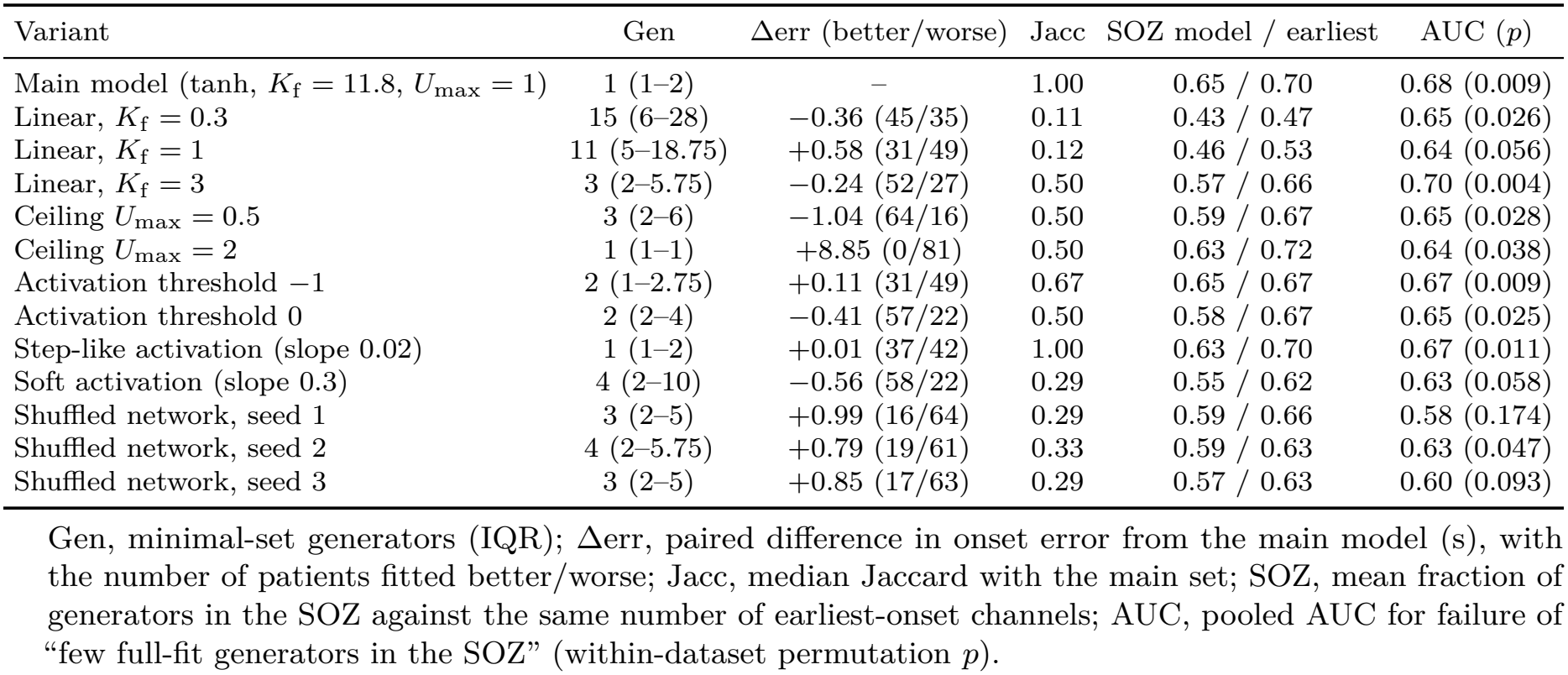
Model form and network checks (82 patients): medians per patient.

